# A simplified method for the blue light hazard risk assessment of stage luminaires

**DOI:** 10.64898/2026.12.14.26370414

**Authors:** Marko Weber, Sarah Nagl, Christian Jeram, Karl Schulmeister, Emmerich Kitz

## Abstract

The present study presents a thorough evaluation of the blue light hazard (BLH) for 30 stage luminaires. A screening approach was applied based on the long-term BLH-limit to identify spotlights requiring detailed radiance analysis. Radiance was determined using both a standard method in accordance with IEC 62471 and a simplified approach.

The measurements show that 18 out of 30 stage luminaires exceeded the BLH limit for prolonged exposure. The simplified approach provides good agreement with the standard method for well-collimated beams and homogeneous source images, which typically represent worst-case scenarios.

The findings confirm that BLH is the dominant photobiological hazard for modern spotlights when measured at realistic distances in theatres. The study lends support to the implementation of ICNIRP-based methodologies in the context of workplace assessments and identifies the simplified method as a pragmatic instrument for worst-case hazard estimation, while also noting its limitations.

## 1. Introduction

Artificial light is ubiquitous at workplaces, including general lighting and laptop and smartphone screens. Such sources do not pose a risk of acute photochemical retinal damage [1]. This paper covers stage luminaires including spotlights, wash lights and floodlights. Regarding photobiological safety, the most relevant type of stage luminaire to consider at the workplace emit a relatively narrow beam, where the divergence of the beam, the “zoom”, can usually be adjusted within a certain range. This type of stage luminaire is often referred to as spotlights. In this paper, this term is meant to also include moving heads and “beam lights” or beam fixtures in general where, depending on the zoom setting, the divergence of the beam might be considerable. Unlike low-power sources or wash lights, spotlights can pose a blue light hazard (BLH) to workers [2, 3]. A metrological assessment is mandatory when compliance with workplace BLH exposure limits (EL) is unclear. The International Commission on Non-Ionizing Radiation Protection (ICNIRP) recommends EL in its guidelines for incoherent visible and infrared radiation [4]. Depending on apparent source size and exposure duration, risk assessment (RA) requires BLH effective irradiance, *E*_B_; or radiance, *L*_B_. Accurate spectral radiance measurements require expensive equipment and experienced operators. A practical alternative converts *E*_B_ to *L*_B_ using the source’s solid angle *Ω* at the position of the detector, subject to source-image homogeneity limitations. This conversion is standardized in IEC 62471 [5] and underlies the simplified method for BLH RA proposed in this paper.

Several groups have proposed BLH RA without radiance measurements. Schulmeister et al. [6] related *E*_B_ to illuminance *E*_V_ of approximately 100 lamps and derived a transformation factor expressing BLH EL as illuminance. Permitted *E*_V_ values were presented as a function of correlated color temperature (CCT). At 500 lx, the BLH EL of ICNIRP [4], IEC 62471 [5] and the American Conference of Governmental Industrial Hygienists (ACGIH®) [7] were not exceeded, except for very high CCTs.

The so-called “Planck Approximation” [8] was proposed by Bauer and is another RA method. It is based on a CCT-dependent pre-calculated *K*_B,v_ value (the ratio of *E*_B_ to *E*_V_ or *L*_B_ to *L*_V_) for a blackbody radiator 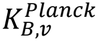 in conjunction with a single *E*_V_ measurement taken at the workplace. Considering the angle subtended by the source α (a circular source was assumed), the intended averaging field of view (FOV) and the BLH EL, three simple equations for the maximum permissible exposure duration (the exposure duration resulting in an exposure level equal to the EL) were derived.

This study aims to identify the most critical photobiological hazard under typical stage conditions, quantify BLH of 30 stage luminaires using different source technologies, and evaluate a practical method to simplify BLH workplace RA. The simplified method is intended for one-site use without complex measurement setups or extensive expertise.

## 2. Materials and methods

### 2.1 Applied standards and guidelines

Several international standards and guidelines are available for quantifying the potential photobiological hazards posed by stage luminaires. Figure 1 provides an overview of the chronology and significance of key standards and guidelines for photobiological safety.

**Figure 1.**
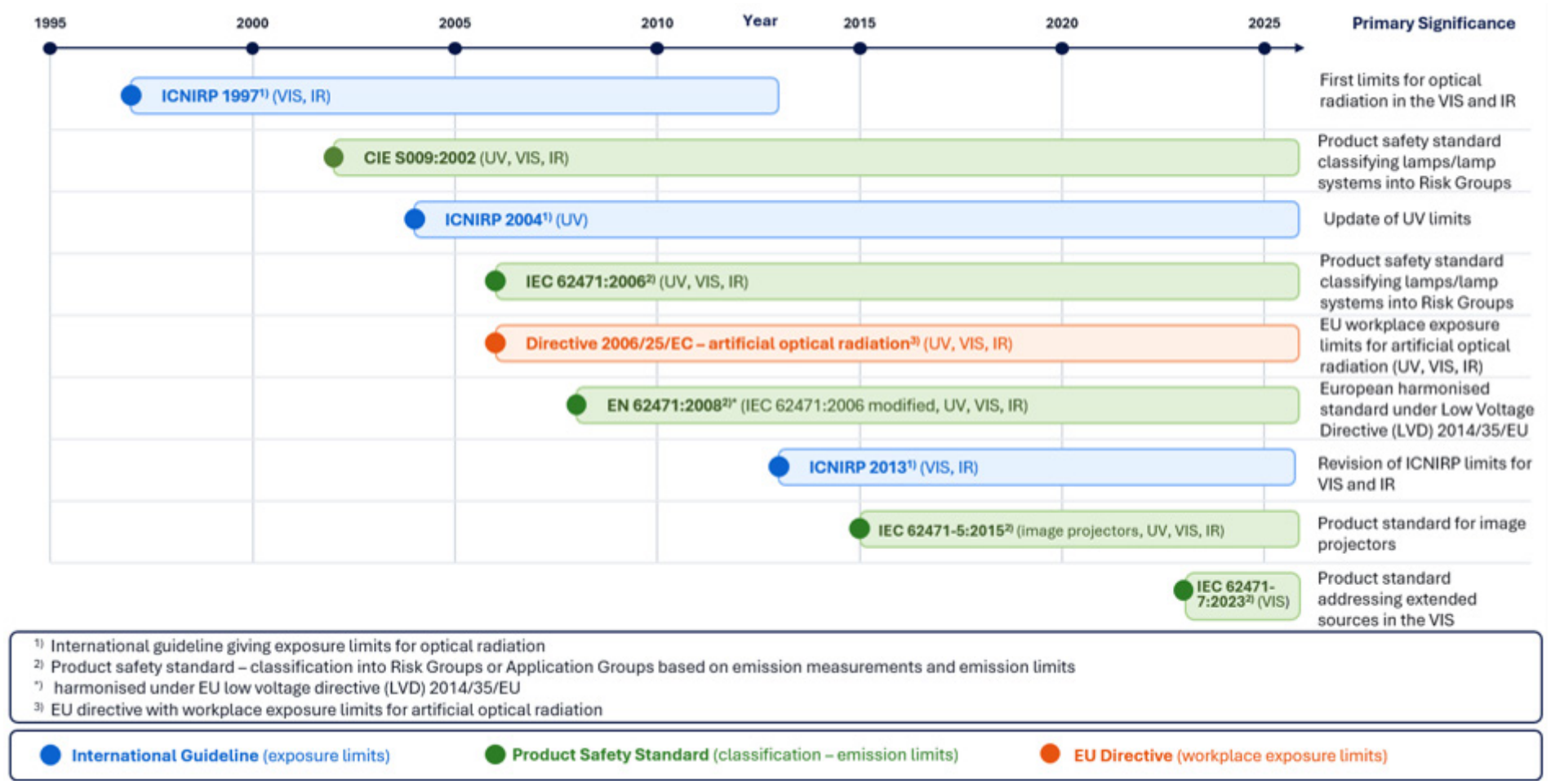
Chronology and significance of key standards and guidelines for photobiological safety.

EU workplace limits for artificial optical radiation are specified in Directive 2006/25/EC (Artificial Optical Radiation Directive, AORD) [9]. Its broadband limits in the visible (VIS) were adopted from ICNIRP 1997 [10]. Although ICNIRP revised certain limits and spectral weighting functions 2013 [4], the AORD remains unchanged and national workplace limits remain binding. IEC 62471 [5] also uses the 1997 retinal thermal limits, spectral weighting functions and averaging field-of-views (FOV), whereas its BLH limits are consistent with ICNIRP 2013. IEC 62471-5 [11] and IEC 62471-7 [12] are fully based on ICNIRP 2013. The IEC 62471 series classify luminaires into Risk Groups (IEC 62471, EN 62471 and IEC 62471-5) or Application Groups (IEC 62471-7), using irradiance and radiance at defined reference distances. IEC 62471:2006 also specifies measurement setups. IEC 62471:2006 (identical to CIE S009:2002) lists exposure limits in clause 4; EN 62471:2008 instead requires the AORD limits. This difference concerns exposure limits only: product Risk Group emission limits are identical in IEC and EN 62471.

Although this paper focuses on BLH, the discussion also summarizes other photobiological hazards. ICNIRP 2013 [4] limits, spectral weighting functions and averaging fields of view were applied as state of the art. The standard method for radiance measurements according to IEC 62471:2006 and EN 62471:2008 served as the reference for the simplified method. Section 2.3 discusses compliance with the AORD when its radiance limit is also applied to sources smaller than 11 mrad.

### 2.2 Basic equations for BLH risk assessment

Most photobiological effects are wavelength dependent. The wavelength dependence can be described by an action spectrum which is used for spectral weighting. For the photochemical retinal hazard (otherwise referred to as the “blue light hazard”, BLH) the blue light effective irradiance *E*_B_ is determined by multiplying the measured spectral irradiance *E*_λ_ by the BLH weighting function *B*(λ) – see Figure 2 - and integration over the relevant wavelength range 300 – 700 nm [4] (for the case of measurement with a spectroradiometer with a certain wavelength step-size, the integral is replaced by a summation):

**Figure 2.**
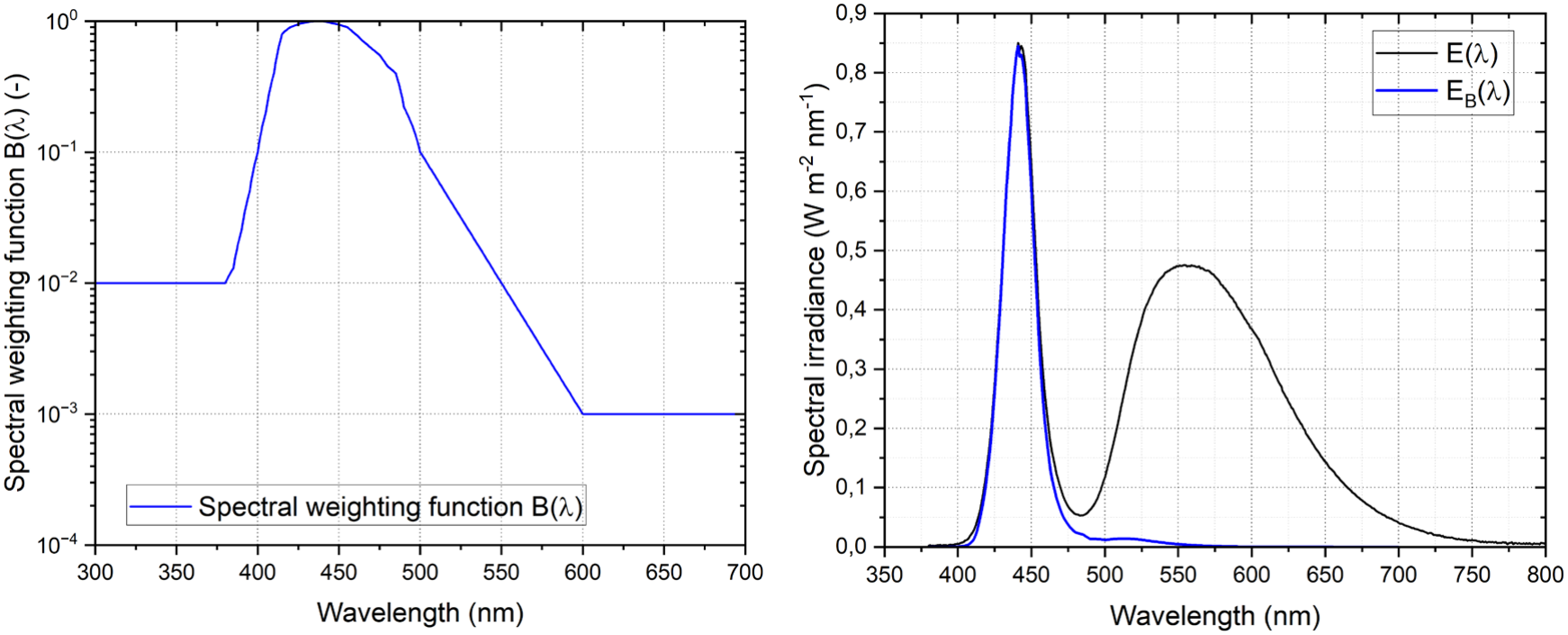
Weighting function *B*(λ) (left figure) and measured spectral irradiance *E*_λ_ (black curve in right figure) of spotlight no. 19 of Table 2 and blue light effective spectral irradiance *E*_Bλ_ (blue curve in right figure) of spotlight no. 19. The area under the blue curve is the blue light effective irradiance *E*_B_.

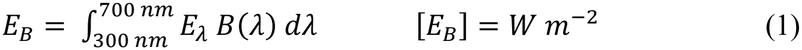

For a BLH risk assessment, the general exposure limit is expressed as radiance, which has to be compared against the BLH weighted radiance *L*_B_.

For the quantity of radiance, the solid angle *Ω* is relevant, which has units of steradian (sr). It can be understood as a two-dimensional, or areal, angular subtense. The following applies to a circular object (e.g. a disk) seen from a direction normal to the surface, see Figure 3. For a disk-shaped object with diameter D seen from a distance d, the exact equation for the plane angle *δ* (specified in units of radian) is given by the arctan function as follows:

**Figure 3.**
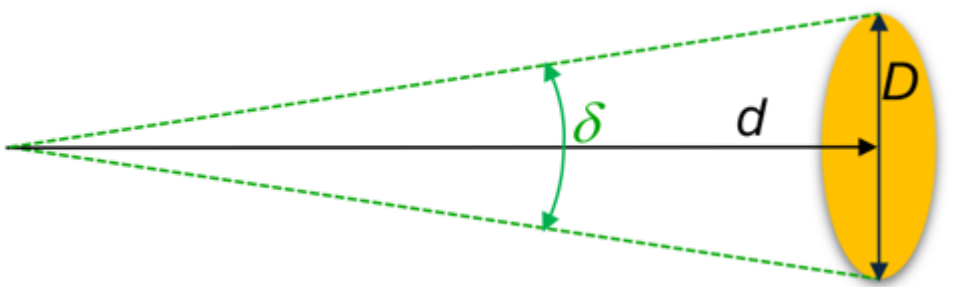
Example of a circular object (depicted from the side) with diameter D subtending the plane angle *δ* as seen from the distance d.

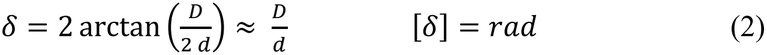

For the small angles considered in this work, diameter divided by distance is sufficiently accurate. The exact solid angle *Ω* of a disk uses the squared sinus; the small-angle approximation is its “angular area”:

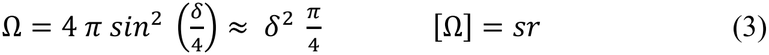

For an object with 10 cm diameter at a distance of 1 m, the difference between the exact and the simplified equation is less than 0.2 %.

The relation between radiance *L* and irradiance *E* is as follows [13] (the cosine factor in the denominator is neglected, since the assessment of spotlights is normal to the emission axis and angles of the source are relatively small):

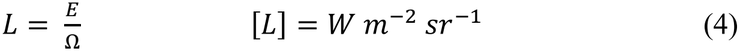

For a source of optical radiation with constant radiance, *Ω* is the solid angle subtended by the source from some distance, and *E* is the irradiance at that distance. For non-constant radiance sources, it is somewhat more complex, and details can be found for instance in [20, 21, 22].

### 2.3 Exposure limits and averaging angles

The BLH weighting function *B*(λ) and radiance dose limit were unchanged between ICNIRP 1997 and 2013. For BLH, the AORD and national EU workplace legislation therefore remain scientifically current and equivalent to IEC 62471:2006. For white light, differences arising from the AORD equation for *B*(λ) at 505–605 nm are negligible.

The BLH exposure limit according to ICNIRP [4] (as well as the other relevant documents) is defined as a radiance dose D for exposure durations between 0.25 s and 10 000 s:

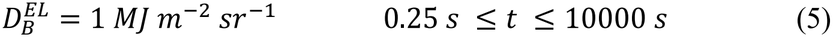

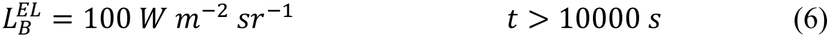

For exposure durations longer than 10000 s, a constant radiance limit of 100 W m^-2^ sr^-1^ is specified. Radiance dose D and radiance L are related via the exposure duration t:

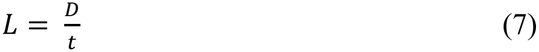

For t = 10 000 s, dividing 1 MJ m^-2^ sr^-1^ by t gives 100 W m^-2^ sr^-1^. For a given *L*_B_, the permitted exposure duration t_max_ is the time at which the radiance dose reaches the exposure limit:

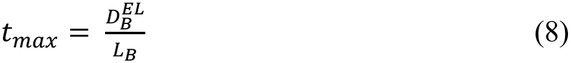

Where the 1997 ICNIRP guidelines [10] and the AORD [9] on the one side and the 2013 ICNIRP guidelines [4], CIE S009 [17] and IEC 62471:2006 [5] on the other side differ is the definition of the averaging angle of acceptance *γ* to average *L*_B_, e.g. radiance is to be averaged over a circular solid angle (also referred to as the averaging field of view, FOV) with angular diameter *γ*. Multiplying the radiance limit by the averaging solid angle, the radiance limit can be converted into an irradiance limit, 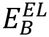, also often referred to as the “small source limit”. Details of the averaging concept and conversion to an irradiance limit are discussed by Schulmeister [14]. According to the ICNIRP 2013 [4], the averaging angle of acceptance *γ*(*t*) varies as function of the exposure duration *t* as given in Table 1.

**Table 1.** Averaging angle of acceptance *γ*(t) as function of the exposure duration t.

| Exposure duration *t* (s) | Angle of acceptance *γ* to average radiance (mrad) |
|---|---|
| *t* < 100 s | 11 |
| 100 s ≤ *t* ≤ 10000 s | 1.1 × *t*<sup>0,5</sup> |
| *t* > 10000 s | 110 |

**Table 2.** Lamp characteristics, measurement distance d_0_, lens diameter D and angle *δ* subtended by D at the measurement distance d_0_, as well measurement location of the thirty evaluated stage luminaires.

| No. | Manufacturer | Type | Light source | d<sub>0</sub><br>(m) | D<br>(cm) | δ<br>(mrad) | Location<sup>a</sup> |
|---|---|---|---|---|---|---|---|
| 1 | ETC | Source Four jr 575 W, profile spot | Halogen | 6.8 | 10 | 14.7 | 1 |
| 2 | ADB Lighting Technologies | Europe F 101 13-59° Fresnel, 1000 W | Halogen | 6.73 | 14 | 20.8 | 1 |
| 3 | Griven | PR1228 ARCO PC 2000 W | Halogen | 6.54 | 19 | 29.1 | 1 |
| 4 | JB Lighting | JBLED A7, 350 W | LED (RGB) | 6.81 | 22 | 32.3 | 1 |
| 5 | Kane | UV Spotlight, Omnilux UV, 400 W | Discharge lamp | 7.06 | 30 | 42.5 | 1 |
| 6 | ARRI | Daylight Compact, 1200 W | HMI | 8.30 | 17.5 | 21.1 | 1 |
| 7 | JB Lighting | P12 Profile, 640 W | LED | 13.3 | 14.0 | 10.5 | 1 |
| 8 | ADB Lighting | Europe DS 205 Profile, 2000 W | Halogen | 13.3 | 20.5 | 15.4 | 1 |
| 9 | Robert Juliat | Alex tungsten followspot CP 91-92, 2500 W | Halogen | 16.1 | 19.0 | 11.8 | 1 |
| 10 | Limax Erkner | Profi 1200, 1200 W | Halogen | 7.0 | 14.5 | 20.7 | 1 |
| 11 | Panasonic | Chip Beamer PT-RZ120B | Laser (blue laser phosphor converted) | 14.9 | 8.5 | 5.7 | 1 |
| 12 | Claypaky | Alpha Profile 800 ST, 800 W | HMI | 8.3 | 12.0 | 14.5 | 1 |
| 13 | - | PAR 64 – CP 62, 1000 W | Halogen | 3.7 | 19.0 | 51.4 | 1 |
| 14 | LDDE | Nano Pix CYC floodlight, 210 W | LED | 3.3 | 60 x 50 | 114 | 1 |
| 15 | LDDE | Nano Pix 2880 HP, 230 W | LED | 3.4 | 120 x 7 | 187 | 1 |
| 16 | Showtec | Stage Blinder 2, 2 x PAR 36, 1300 W | Halogen | 11.5 | 12.0 | 10.4 | 2 |
| 17 | Martin | MAC Quantum Profile, 475 W | Pc-wLED | 14.5 | 10.0 | 6.9 | 2 |
| 18 | Robe | Robin LEDWash 600+, 37 x 15 W | 37 x RGBW | 14.0 | 24.5 | 17.5 | 2 |
| 19 | Martin | MAC Ultra Performance, 1150 W | 84 x 20 W white LEDs | 9.97<sup>b</sup> | 16.0 | 16.0 | 3 |
| 20 | Robe | T2 Profile, 850 W | LED, multi-spectral | 6.0<sup>b</sup> | 18.0 | 30.0 | 3 |
| 21 | Robe | TX1 PosiProfile, 500 W | LED, multi-spectral | 6.0<sup>b</sup> | 15.0 | 25.0 | 3 |
| 22 | Robe | T1 Profile, 550 W | LED, multi-spectral | 6.0<sup>b</sup> | 13.5 | 22.5 | 3 |
| 23 | Robe | T11 Profile, 350 W | LED, multi-spectral | 6.0<sup>b</sup> | 14.5 | 24.2 | 3 |
| 24 | Robe | Forte, 1000 W | HCF white LED engine | 6.0<sup>b</sup> | 18.0 | 30.0 | 3 |
| 25 | Robe | Painte, 310 W | White LED | 6.0<sup>b</sup> | 11.0 | 18.3 | 3 |
| 26 | Robe | Forte, 1000 W | HP white LED engine | 6.0<sup>b</sup> | 18.0 | 30.0 | 3 |
| 27 | Robe | Esprite, 650 W | HP white LED engine | 6.0<sup>b</sup> | 14.5 | 24.2 | 3 |
| 28 | Robe | LEDBeam 350, 450 W | 12 x 40 W RGBW | 6.0<sup>b</sup> | 19.5 | 32.5 | 3 |
| 29 | Robe | Footsie 2, 85 W | LED, 48 x 4 W (TW and WW) or 3 W (RGBW) | 1.5<sup>b</sup> | - | - | 3 |
| 30 | Robe | iForte LTX WB | White LED | 6.0<sup>b</sup> | 23.0 | 38.3 | 3 |

<sup>a</sup>1: Next Liberty, Kaiser-Josef-Platz 10, 8010 Graz, Austria, 2: Tama Club, Niezlomnych 2, 61-894 Poznan, Poland, 3: Test house for Laser, LED & Lamp Safety, Seibersdorf Labor GmbH, 2444 Seibersdorf, Austria
<sup>b</sup>measurements were performed at different distances

For t < 100 s, the averaging angle is 11 mrad. Time-dependent *γ* accounts for eye movements that enlarge the irradiated retinal area and reduce time-averaged retinal irradiance [14]. ICNIRP [4] allows a larger *γ* when the visual task and behavior can be characterized and a safety analysis accounts for more realistic eye movements.

If a given optical source (or rather, the retinal image) is smaller than the averaging angle of acceptance, it is not necessary to physically realize an averaging solid angle for the measurement of radiance. It is fully equivalent to compare the irradiance *E*_B_, measured with an “open” field of view (e.g. not restricted by a field stop) with an irradiance limit 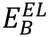 obtained as follows:

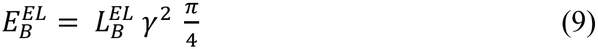

The resulting limits are:

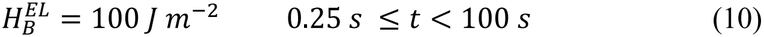

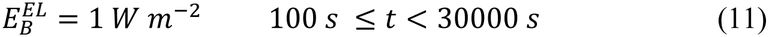

For exposure durations longer than 100 s, the t-dependence of the averaging solid angle compensates for the 1/t dependence of the limit expressed as radiance, and a constant irradiance limit of 1 W m^-2^ results. For exposure durations less than 100 s, *γ* = 0.011 rad and the limit is expressed as radiant exposure of 100 J m^-2^. As also clearly stated in the ICNIRP guidelines [4], it is noted that the irradiance limits are really the same limits as given in equations 5 and 6, but they are expressed with a different radiometric and quantitative concept. This is important since sometimes the (mis-)interpretation is that if the source is smaller than for instance 11 mrad, the limits of equation 10 and 11 “must” be used. It is also noted that for exposure durations t ≥ 10000 s, the limit of 1 W m^-2^ and the measurement with an open FOV apply for sources as large as 110 mrad. Thus, ICNIRP in the 2013 guidelines does not refer to this limit as the “small source limit”.

The limits given in equation 10 and 11 are also found in CIE S009 [17] and IEC 62471:2006 [5], where, however, it is somewhat inconsistently defined for sources smaller than 11 mrad and is referred to as the “small source” BLH exposure limit. For the determination of radiance *L*_B_, these standards in Table 5.5, for exposure durations up to 10000 s (e.g. including 10000 s with the equation 0,0011· √t giving the angle in radian), define the averaging angle in the same as given in Table 1 above. However, also in Table 5.5, for t ≥ 10000 s, the averaging angle is “rounded” to 0,1 rad. This is neither consistent with other documents such as the 2000 ICNIRP [18] laser guidelines (footnote 2 of Table 5) nor with the derivation of limit of 1 W m^-2^ that applies for t > 100 s.

The ICNIRP 2013 BLH assessment used here is also compliant with the AORD [9] under the following interpretation. Annex I specifies no averaging angles for non-coherent radiation, but Article 4 requires assessment, measurement and calculation methodologies to follow CIE recommendations. The implied standard is CIE S009 [17], whose averaging angles *γ*(t) can therefore be applied. Despite the ambiguity at t ≥ 10000 s discussed above, we consider *γ* = 0.11 rad compliant: this follows from the CIE S009 Table 5.5 equation at 10 000 s, underlies the small-source limits and is used in Appendix D.1.1 of the official AORD implementation guide [19]. The Austrian workplace inspection guideline [20] also specifies *γ* = 110 mrad. Its Table 1, Footnote 7 permits the radiance dose limit for sources below 11 mrad, harmonizing EN 62471 Risk Group emission limits with the Austrian AORD exposure limits.

IEC 62471-5 [11] defines a 110 mrad averaging angle for Risk Group 0 (10 000 s). It is frequently used to classify spotlights because of their similarity to image projectors. IEC 62471-7:2023 [12] is another appropriate classification standard. Classification under [5], [11] and [12] uses reference distances ≤ 1 m, whereas performer exposure distances on stages typically exceed 1 m.

### 2.4 Radiation sources and measurement locations

Thirty stage luminaires employing different light source technologies (LED, HMI, laser-based phosphor systems, halogen) were evaluated between February 2023 and April 2024. Most of the considered stage luminaires were spotlights but also wash lights and floodlights were evaluated. Measurements were conducted in laboratory conditions in the test house of Seibersdorf Labor GmbH (Austria) and in operational theatre environments in Graz (Austria) and Poznan (Poland). Table 2 gives an overview of the tested stage luminaires. The chosen measurement distance d_0_ represented a realistic exposure distance of actors in the stage.

Field tests were conducted at the “Next Liberty” theatre in Graz and Tama Club in Poznan, a venue for varying events. The Polish measurements provided inter-comparability data for partners in the PEROSH (“Partnership for European Research in Occupational Safety and Health”) project “High-Power Spotlights Risk Assessment” (HiPoSisAs) [21]. Field tests used one distance and setting per spotlight, usually the smallest focus/zoom setting was used in Graz.

For the measurements conducted in the laboratory, several measurement distances (e.g. 2 m to 15 m) and different spotlight settings (regarding zoom, color) were considered.

The angle *δ* given in column 7 of Table 2 is the plane angle subtended by the diameter D of the front lens of the spotlight as seen from the measurement distance d_0_ (see also Figure 8):

<u>Example 1:</u>

For spotlight no. 1 d_0_ = 6.8 m, D = 10 cm = 0.1 m

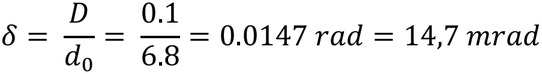

### 2.5 BLH assessment

#### 2.5.1 Long-term BLH assessment

The BLH assessment first determined whether the permitted exposure duration exceeded 10000 s. Spectral irradiance *E*_λ_ was measured with a calibrated Flame-S diode-array spectrometer (Ocean Insight) and an open FOV. Input optics comprised an ISP-50-8-I integrating sphere (Ocean Insight) or CC-3-UV-S cosine corrector, connected by a QP600-2-SR-BX optical fiber. *E*_B_ was calculated using *B*(λ) according to equation (1). Ambient-light spectra were measured and subtracted for every spectral measurement.

To assess whether a spotlight does not exceed the limit for prolonged exposure, the exposure duration of 10000 s and the corresponding *γ* of 110 mrad were considered (see Table 1 and Figure 4). The column *δ* in Table 2 shows that the plane angle which was subtended by the diameter D of the front lens and the measurement distance d_0_ was smaller than 110 mrad for all measured spotlights and therefore *L*_B_ was calculated according to equation (3) as follows:

**Figure 4.**
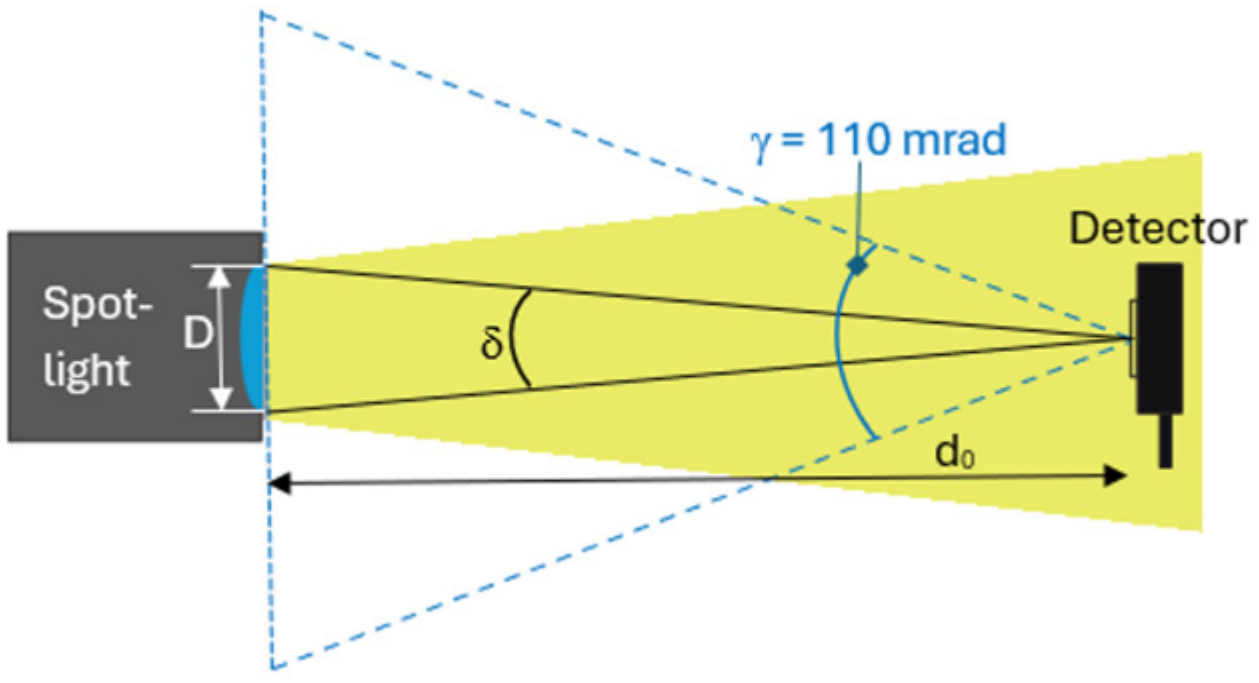
Measurement setup for the measurement of *E*_λ_ using an open FOV. As the angle *δ* subtended by the diameter D of the front lens and the measurement distance d_0_ was smaller than *γ* =110 mrad it is not necessary to establish an averaging FOV.

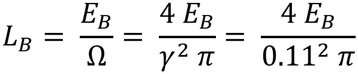

In case *L*_B_ < 100 W m^-2^ sr^-1^ (which is the exposure limit 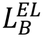 for t ≥ 10000 s) no further measurements were required.

<u>Example 2:</u>

For spotlight no. 3 in Table 2 (Griven PR1228 ARCO PC 2000 W) a BLH effective irradiance *E*_B_ of 0.4 W m^-2^ was measured 6.54 m in front of the spotlight. Consequently *L*_B_ = 42.1 W m^-2^ sr^-1^ and *t*_max_ > 10000 s.

For circular sources with constant radiance (top-hat profiles), *L*_B_ > 100 W m^-2^ sr^-1^ implies that the permitted exposure duration t_max_ < 100 s when the time-dependent averaging angle is considered. Such sources therefore have t_max_ either above 10000 s or below 100 s; below 100 s, *γ* = 11 mrad applies. Non-circular or non-uniform sources can have t_max_ between 100 s and 10 000 s. As a simplified worst-case approach, this study generally uses *γ* = 11 mrad when *L*_B_ determined in this subsection exceeds 100 W m^-2^ sr^-1^.

If *L*_B_ > 100 W m^-2^ sr^-1^, radiance measurements were continued with a smaller averaging FOV according to IEC 62471 (referred to here as stdBLH assessment) and with the proposed simplified method.

#### 2.5.2 Lamp safety standard assessment (stdBLH)

For the measurement of *L*_B_ according to the lamp safety standard, the standard method as described in subclause 5.2.2.1 of IEC 62471 and shown in Figure 5 was used in two different ways.

**Figure 5.**
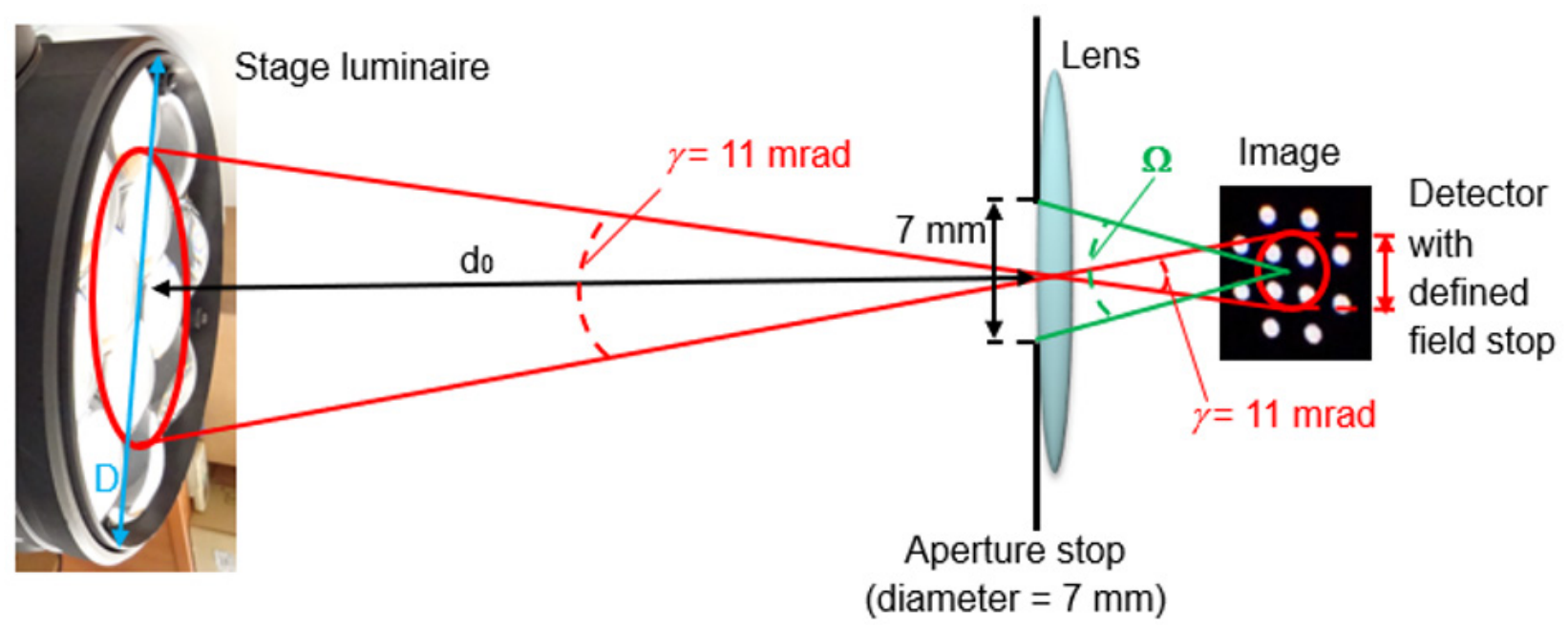
Example of an imaging device for radiance measurements.

1. A plano-convex lens (focal length = 300 mm) with a circular 7 mm diameter aperture stop was placed at the measurement distance d_0_ in front of the spotlight and aligned towards the spotlight. An integrating sphere was placed at a position behind the lens where a sharp image of the spotlight was obtained at the plane of the entrance port of the integrating sphere. At the entrance port of the integrating sphere, a circular field stop was placed to realize a FOV (angle of acceptance *γ*) of 11 mrad. The integrating sphere was connected via optical fiber with a diode-array spectrometer. The radiance measurement setup using the standard method is shown in Figure 6. The measured spectral radiance was corrected by the spectral transmittance of the plano-convex lens.
2. “Artificial eye setup”: This setup includes a plano-convex lens (focal length = 35 mm) with a circular 7 mm diameter aperture stop. A CCD camera was placed behind the lens on a motorized precision linear table. The lens produced an image of the light source at the chip of the CCD camera (see Figure 7). By varying the distance between the lens and the CCD camera, different accommodation conditions were realized. To calibrate the images in terms of power, the power through the 7 mm aperture was measured with a calibrated thermopile detector. These power levels were assigned to the sum of pixel values measured with the CCD-camera for the respective distance. By knowing the total power within the 7 mm aperture and the ratio between photobiological effective power to the total power, the photobiological effective radiance *L*_B_ was calculated for the relevant plane averaging angle *γ* for the most restrictive accommodation condition. All images taken with the CCD-camera were analysed by means of a computer software. The computations were performed with circular integration areas. A more detailed description of the artificial eye setup is given in [22].

**Figure 6.**
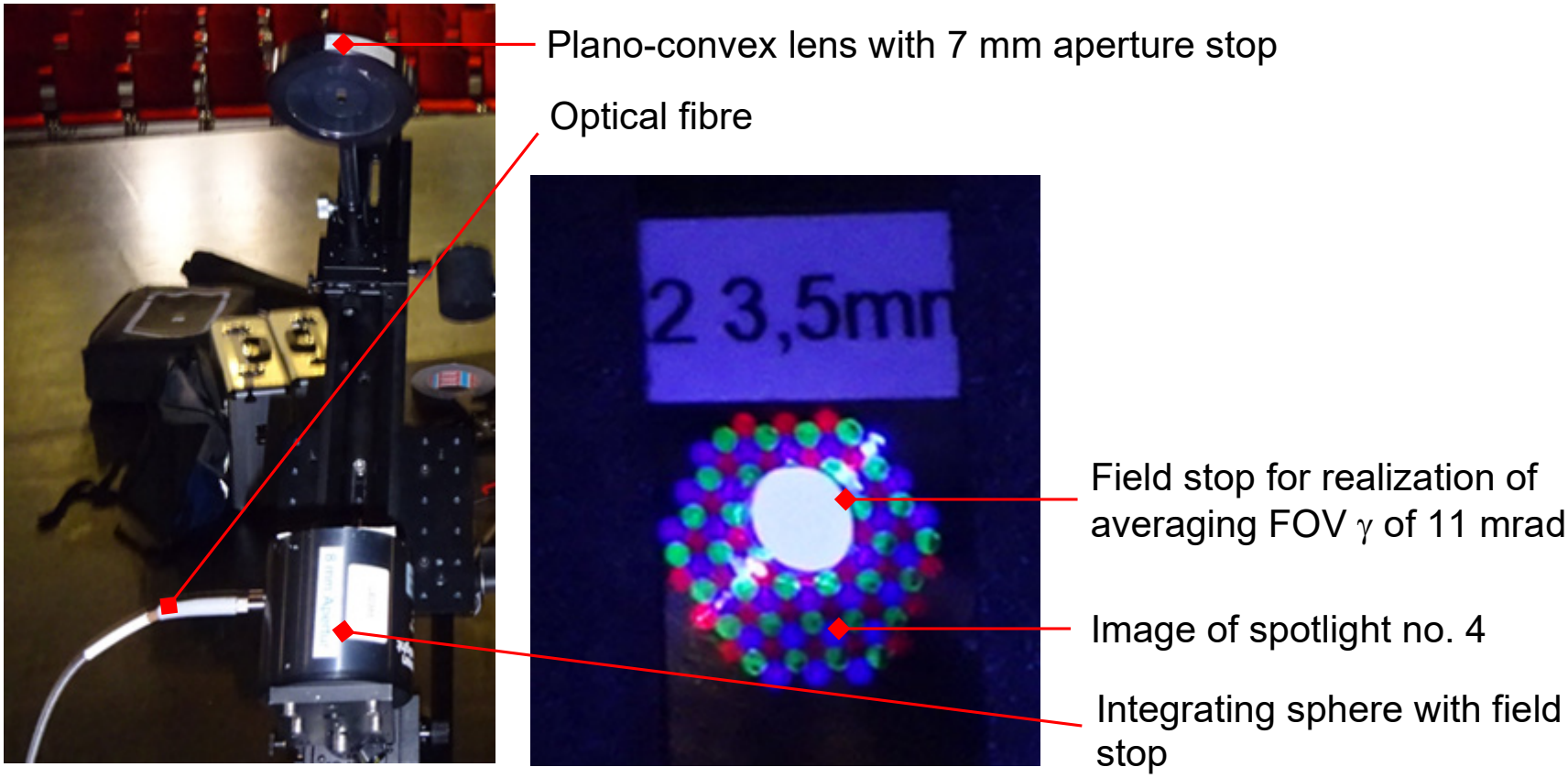
Measurement setup for radiance using the standard method (left figure) and image of spotlight no. 4 according to Table 2 at the field stop of the integrating sphere (right figure). The integrating sphere was shifted horizontally and vertically within the image to maximize the spectral irradiance of the blue LEDs of the spotlight. As the distance between the principal (nodal) plane of the lens and the field stop was 318 mm, a field stop with a diameter of 3.5 mm was used to realize an averaging FOV *γ* = 11 mrad.

**Figure 7.**
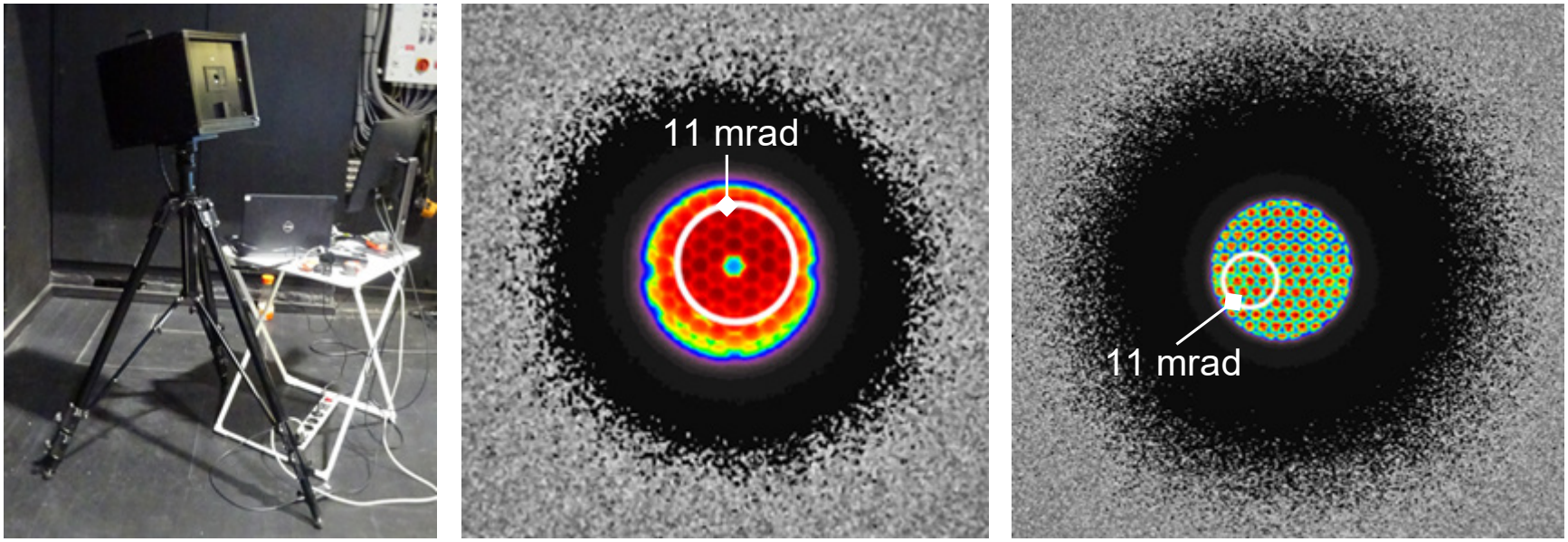
Mobile artificial eye setup during field test measurements (left figure) and images of spotlight no. 19 (central figure) and no. 24 (right figure) taken with the CCD camera. The white circles in the central and right figure show the area with the highest power in the image within a FOV *γ* = 11 mrad.

**Figure 8.**
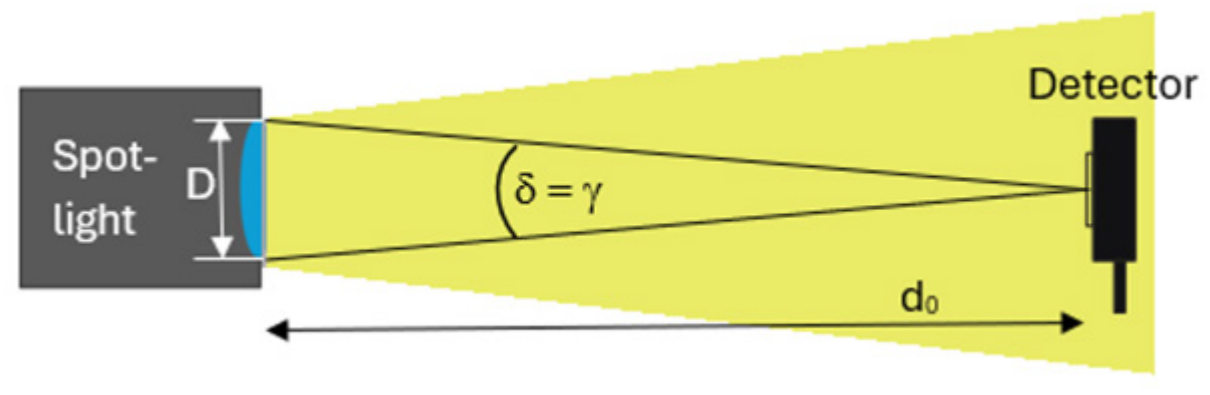
Measurement situation for simBLH.

The artificial eye setup was used for the measurements in the laboratory, complementing the radiance measurements with a field stop and an integrating sphere. A mobile version of the artificial eye setup was additionally used in the field test measurements (see Figure 7). The whole artificial eye setup was covered by a black matted metallic box to minimize the influence of ambient light.

The artificial eye was used only for white-light sources (halogen, HMI and phosphor-converted white LEDs), excluding RGB or multispectral LEDs. Analysis assumes identical spectral distributions at every CCD pixel, which is unsuitable for RGB sources given the camera’s spectral sensitivity. White sources also show small pixel-to-pixel spectral variations, but comparison with the imaging-lens spectroradiometer method described in (1) showed only small differences.

#### 2.5.3 Simplified approach (simBLH)

The simplified approach is based on the measurement of the spectral irradiance *E*_λ_ using an open FOV and averaging radiance over the front lens of the spotlight – see Figure 8. This approach is similar to the alternative method as described in subclause 5.2.2.2 of [5] but without placing a field stop directly in front of the light source.

The most restrictive spotlight settings regarding photobiological hazards is usually when the best collimated beam is used (smallest possible divergence of the beam, smallest possible zoom). In this case, at the distances relevant for exposure, the front lens of the spotlight is usually flashed (fully illuminated, for a discussion see for instance [23]), and a relatively homogeneous radiance profile is obtained across the front lens (see spotlight images in Figure 7). For the retinal thermal hazard, the diameter of the front lens determines also the angular subtense *α* of the apparent source as defined in IEC 62471 (50 % emission points, e.g. points where the radiance/power decreases to 50 % of the max. radiance/power).

<u>Example 3:</u>

For spotlight no. 19 (Martin, MAC Ultra Performance, 1150 W, Zoom 11°, CCT ∼ 5800 K) a BLH effective irradiance *E*_B_ of 23.9 W m^-2^ was measured 9.97 m (d_0_) in front of the spotlight. The diameter D of the front lens is 0.16 m.

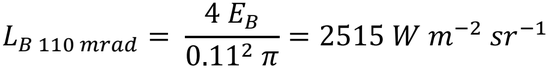

As *L*_B 110 mrad_ > 100 W m^-2^ sr^-1^ (which is the exposure limit 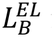 for t ≥ 10000 s) further measurements were required to determine the maximum exposure duration *t*_max_.

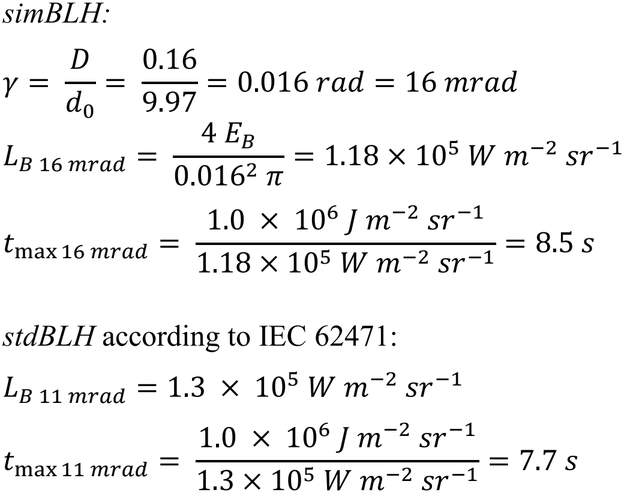

The comparison of the two different methods shows that similar results were obtained.

<u>Example 4:</u>

For spotlight no. 4 (JB Lighting JBLED A7, 350 W) a BLH effective irradiance *E*_B_ of 17.1 W m^-2^ was measured d_0_ = 6.81 m in front of the spotlight. The diameter D of the front lens is 0.22 m.

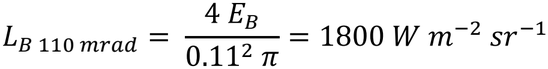

As *L*_B 110 mrad_ > 100 W m^-2^ sr^-1^ further measurements were required to determine the maximum exposure duration *t*_max_.

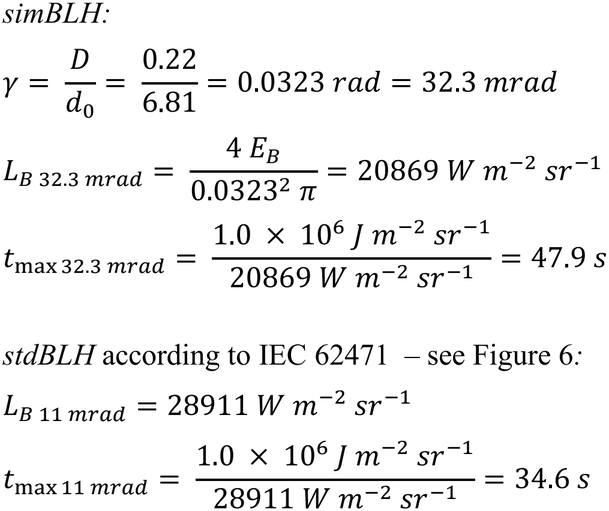

The comparison of the two different methods shows that with the more complex but more accurate stdBLH (using *γ* = 11 mrad as specified in [4] and [5]) a higher BLH effective radiance *L*_B_ was measured and that the maximum exposure duration *t*_max_ was consequently also more restrictive as compared to the simBLH (using *γ* = 32.3 mrad). The deviation in the results can be explained for spotlight no. 4 as follows. The spotlight uses RGB-LEDs as light sources – see image of the source in Figure 6. When using simBLH, *L*_B_ was averaged over the whole source as seen through the flashed lens (32.3 mrad) and consequently all blue, red and green LEDs were included in this value. In case of stdBLH, a much smaller *γ* was used and it was possible to maximize the spectral radiance in the blue by moving the field-stop within the image and looking for blue “hot-spots”. Consequently, the spectral radiance obtained with stdBLH was more bluish compared to the spectral radiance measured with simBLH.

## 3. Results

### 3.1 Overview

Table 3 shows an overview of the measured BLH effective radiances *L*_B_ averaged over a FOV of *γ* = 110 mrad. Twelve of the tested stage luminaires did not exceed the limit of 100 W m^-2^ sr^-1^ so that t_max_ ≥ 10000 s. For these stage luminaires it can be concluded that the exposure limit for BLH according to ICNIRP and AORD should not be exceeded at the locations where these stage luminaires are used and no further measurements or analysis should be necessary.

**Table 3.**
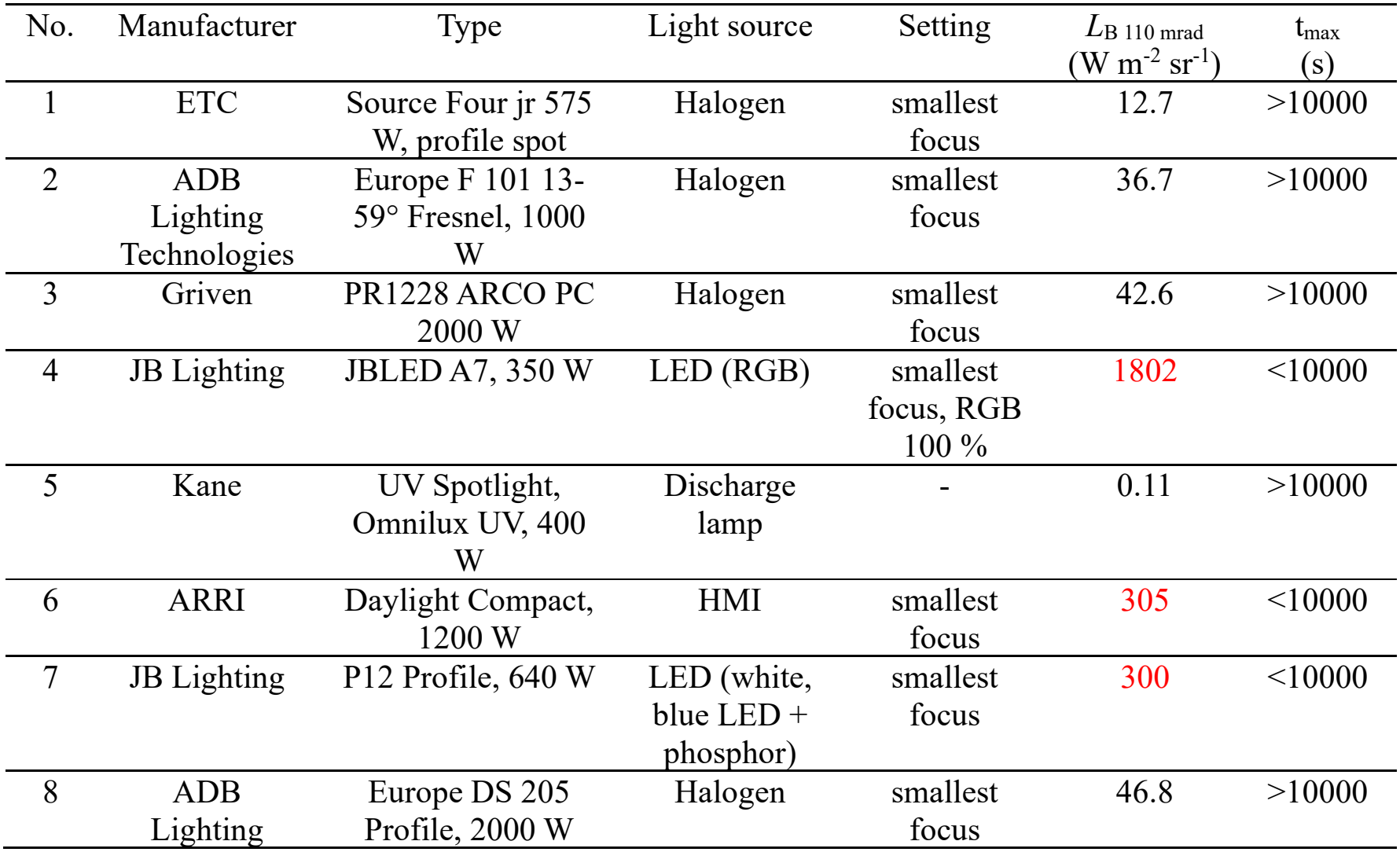
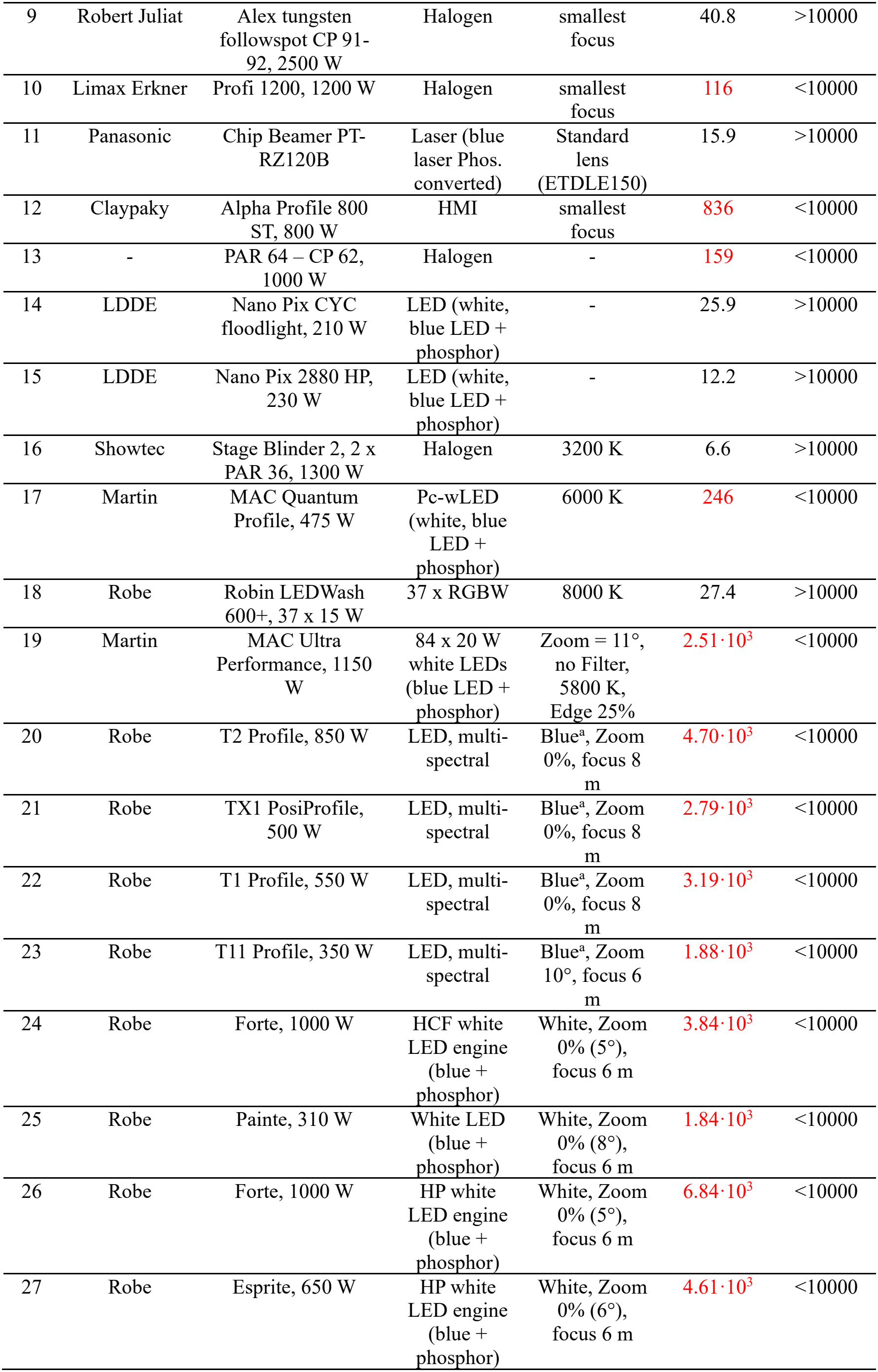
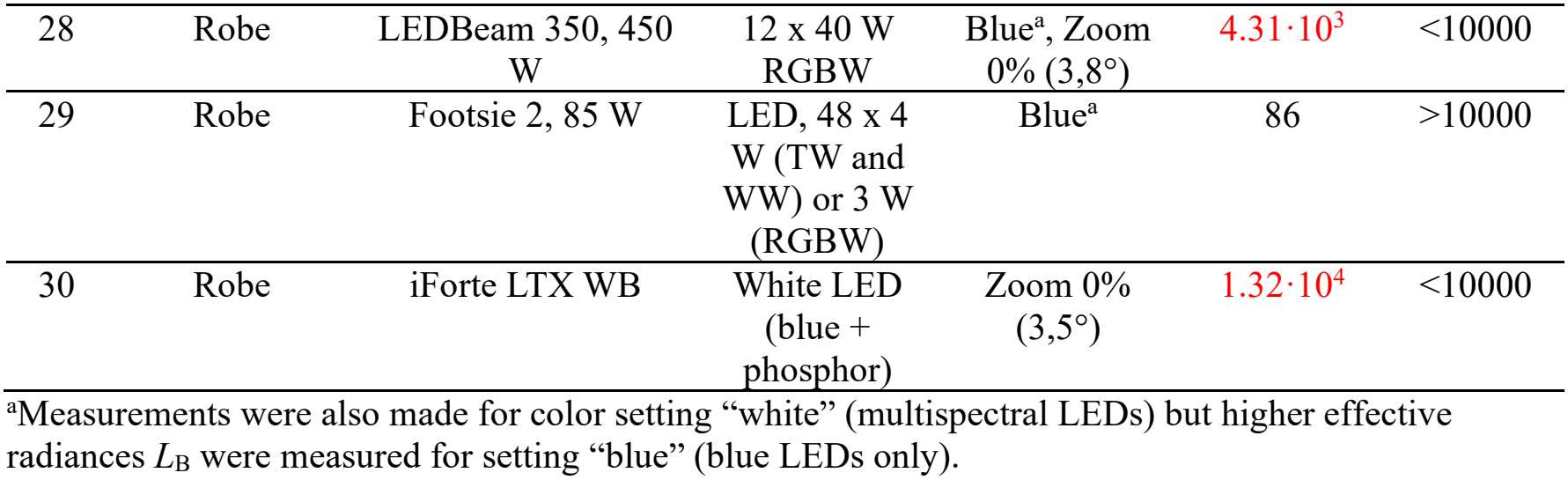
Results for BLH effective radiance averaged over a FOV of *γ* = 110 mrad.

Eighteen stage luminaires have exceeded the limit of 100 W m^-2^ sr^-1^ so that t_max_ < 10000 s. These eighteen stage luminaires were additionally measured and analyzed using an averaging FOV of 11 mrad and the measurement methods as described in section 2.5.2. Additionally, the eighteen stage luminaires were analyzed using the simplified approach as described in section 2.5.3. These results are presented in Table 4.

**Table 4.** Results for BLH effective radiance *L*_B_ averaged over a FOV of *γ* = 11 mrad and corresponding maximum exposure duration t_max_ using the radiance measurement method according to the stdBLH and results obtained with the simBLH. In case of the simplified method the averaging FOV was different from 11 mrad (see 2.5.2). In this table, only stage luminaires were considered which exceeded the limit of 100 W m^-2^ sr^-1^ (averaging FOV 110 mrad).

| No. | Stage luminaire | simBLH<br>(see 2.5.3) |  |  | stdBLH<br>(see 2.5.2) |  | *L*<sub>B simBLH</sub> / *L*<sub>B stdBLH</sub><br>(%) |
|  |  | δ<br>(mrad) | *L*<sub>B simBLH</sub><br>(W m<sup>-2</sup> sr<sup>-1</sup>) | t<sub>max simBLH</sub><br>(s) | *L*<sub>B stdBLH</sub><br>(W m<sup>-2</sup> sr<sup>-1</sup>) | t<sub>max stdBLH</sub><br>(s) |  |
|---|---|---|---|---|---|---|---|
| 4 | JB LED A7 | 32.3 | 20887 | 47.9 | 28911 | 34.6 | 72.2 |
| 6 | ARRI Daylight Compact | 21.1 | 8312 | 120.3 | 17294 | 57.8 | 48.1 |
| 7 | JB Lighting P12 Profile | 10.5 | 32745 | 30.5 | 30820 | 32.4 | 106.2 |
| 10 | Limax Erkner Profi 1200 | 20.7 | 3269 | 305.9 | 6747 | 148.2 | 48.4 |
| 12 | Claypaky Alpha Profile 800 ST | 14.5 | 48379 | 20.7 | 73905 | 13.5 | 65.5 |
| 13 | PAR 64 – CP 62 | 51.4 | 729 | 1371 | 1500 | 666.7 | 48.6 |
| 17 | Martin MAC Quantum Profile | 6.9<br>(11)<sup>a</sup> | 62641<br>(24581)<sup>a</sup> | 16.0<br>(40.7)<sup>a</sup> | 22306 | 44.8 | 280.8<br>(110)<sup>a</sup> |
| 19 | Martin MAC Ultra Performance | 16.0 | 118109 | 8.5 | 129517 | 7.7 | 91.2 |
| 20 | Robe T2 Profile | 30,0 | 63225 | 15.8 | 116088 | 8.6 | 54.5 |
| 21 | Robe TX1 PosiProfile | 25.0 | 53998 | 18.5 | 66481 | 15.0 | 81.2 |
| 22 | Robe T1 Profile | 22.5 | 76294 | 13.1 | 99433 | 10.1 | 76.7 |
| 23 | Robe T11 Profile | 24.2 | 38883 | 25.7 | 71667 | 14.0 | 54.3 |
| 24 | Robe Forte HCF | 30.0 | 51575 | 19.4 | 60744 | 16.5 | 84.9 |
| 25 | Robe Painte | 18.3 | 66094 | 15.1 | 149789 | 6.7 | 44.1 |
| 26 | Robe Forte HP | 30.0 | 91968 | 10.9 | 108391 | 9.2 | 84.8 |
| 27 | Robe Esprite | 24.2 | 95603 | 10.5 | 95677 | 10.5 | 99.9 |
| 28 | Robe LEDBeam 350 | 32.5 | 49324 | 20.3 | 58311 | 17.1 | 84.6 |
| 30 | Robe iForte | 38.3 | 108640 | 9.2 | 113388 | 8.8 | 95.8 |

<sup>a</sup>Because the angular subtense of the lens was smaller than 11 mrad, using the simplified method overestimated the hazard. In this case, for the simplified method, the irradiance can and should be divided by the solid angle associated to *γ* = 11 mrad (see also 3.2).

**Table 5.** Comparison of the BLH effective radiance measured with the simplified method (simBLH) and with the artificial eye setup (stdBLH) for stage luminaire no. 27. The measurements were conducted at different measurement distances using different zoom settings. The source size (determined at the 50 % radiance points) is given for comparison with the angular subtense of the lens.

| Measur. distance<br>(m) | Zoom<sup>a</sup><br>(°) | simBLH<br>(see 2.5.3) |  | Artificial eye (AE) setup<br>(see 2.5.2) |  |  | Ratio<br>*L*<sub>B simBLH</sub> / *L*<sub>B stdBLH</sub><br>(%) | Ratio<br>source size / δ<br>(%) |
|  |  | δ<br>(mrad) | *L*<sub>B simBLH</sub><br>(W m<sup>-2</sup> sr<sup>-1</sup>) | Source size<br>(mrad) | *γ*<br>(mrad) | *L*<sub>B stdBLH</sub><br>(W m<sup>-2</sup> sr<sup>-1</sup>) |  |  |
|---|---|---|---|---|---|---|---|---|
| 2 | 6 | 73 | 9.11E+04 | 70.4 | 11 | 1.08E+05 | 84 | 97 |
|  | 28 | 73 | 1.13E+04 | 23.1 | 11 | 1.01E+05 | 11 | 32 |
|  | 50 | 73 | 2.01E+03 | 9.2 | 11 | 8.02E+04 | 3 | 15 |
| 4 | 6 | 36 | 9.37E+04 | 35.5 | 11 | 9.89E+04 | 95 | 99 |
|  | 28 | 36 | 1.29E+04 | 11.8 | 11 | 9.53E+04 | 14 | 33 |
|  | 50 | 36 | 2.14E+03 | 4.7 | 11 | 2.39E+04 | 9 | 31 |
| 6 | 6 | 24 | 9.56E+04 | 23.9 | 11 | 9.57E+04 | 100 | 99 |
|  | 28 | 24 | 1.35E+04 | 7.9 | 11 | 6.42E+04 | 21 | 46 |
| 10 | 6 | 15 | 9.64E+04 | 14.3 | 11 | 9.40E+04 | 103 | 96 |
|  | 28 | 15 | 1.54E+04 | 4.8 | 11 | 2.76E+04 | 56 | 73 |

<sup>a</sup>Zoom 6° (best collimated beam) according to Table 5 = Zoom 0 % according to Table 3; Zoom 50° (most divergent beam) according to Table 5 = Zoom 100 % according to Table 3; Focus distance = Measurement distance

### 3.2 stdBLH vs. simBLH

For those spotlights where t_max_ < 10 000 s (Table 4), similar results can be obtained with stdBLH and simBLH. For stage luminaires no. 7, 19, 27 and 30 the deviation between the different methods regarding BLH effective radiance *L*_B_ and the permitted exposure duration t_max_ is less than 10 %.

The simplified method produces accurate results when the averaging solid angle for simBLH (i.e. the lens) is close to the required averaging angle as defined by ICNIRP of *γ* = 11 mrad). An example is stage luminaire no. 7.

Furthermore, the simplified method produces accurate results when the front lens is fully flashed (illuminated across its whole diameter) with a relatively homogeneous image (see Figure 9). Examples are stage luminaires no. 19, 27 and 30.

**Figure 9.**
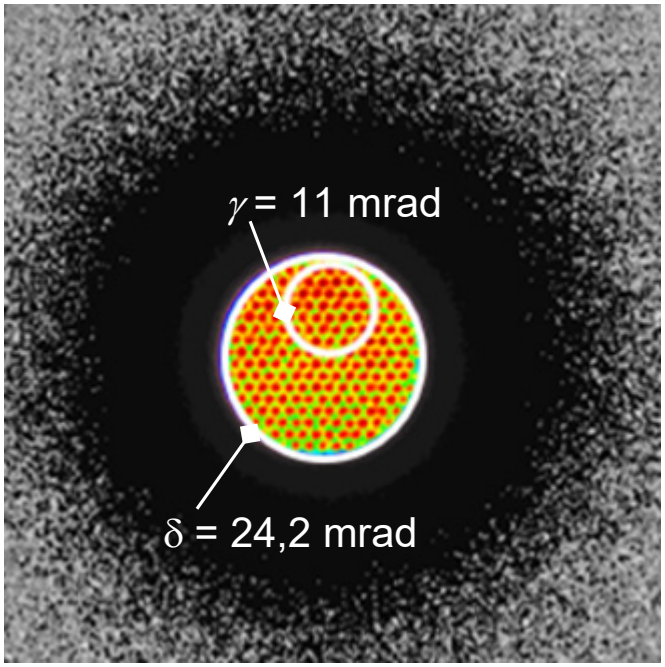
Image of stage luminaire no. 27 (Robe Esprite) taken with the “artificial eye” setup (accommodation distance = ∞, zoom = 0 % = 5.5°, focus @ 6 m). The image shows that the front lens is fully flashed. The small white circle shows the highest power within a FOV of 11 mrad. The large white circle shows the diameter of the front lens (D = 14.5 cm, d_0_ = 6 m → *δ* = 24.2 mrad). As the image pattern across the whole lens is relatively homogeneous, the radiance is similar when averaged over the FOV of 11 mrad (small white circle) or over the whole front lens (large white circle).

The simplified method is more restrictive than the standard method in case *δ* < 11 mrad. An example is stage luminaire no. 17. In this case, the solid angle subtended by *γ* = 11 mrad should be used to calculate *L*_B_.

<u>Example 5:</u>

For stage luminaire no. 17 a BLH effective irradiance *E*_B_ of 2.34 W m^-2^ was measured 14.5 m (d_0_) in front of the front lens (D = 0.1 m) of the stage luminaire using an open FOV.

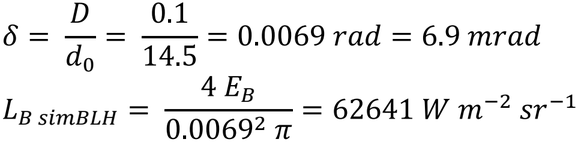

In this case *L*_B simBLH_ is much higher than *L*_B stdBLH_ (= 22306 W m^-2^ sr^-1^)

In case *γ* = 11 mrad (= FOV_stdBLH_) is used:

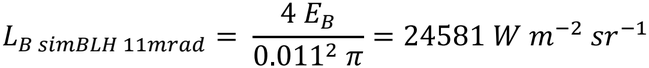

The BLH effective radiance *L*_B simBLH 11mrad_ of 24581 W m^-2^ sr^-1^ matches well with the BLH effective radiance *L*_B stdBLH 11mrad_ of 22306 W m^-2^ sr^-1^ as determined with the standard method (*L*_B simBLH 11mrad_ / *L*_B stdBLH 11mrad_ = 1.10 = 110 %).

The simplified method is less restrictive than the standard method (e.g. underestimates the hazard) in case *δ* > 11 mrad if the image of the source is not homogeneous (e.g. includes hot spots) or/and in case the front lens is not fully flashed. Examples for an inhomogeneous image and for a not fully flashed lens are shown in Figure 10.

**Figure 10.**
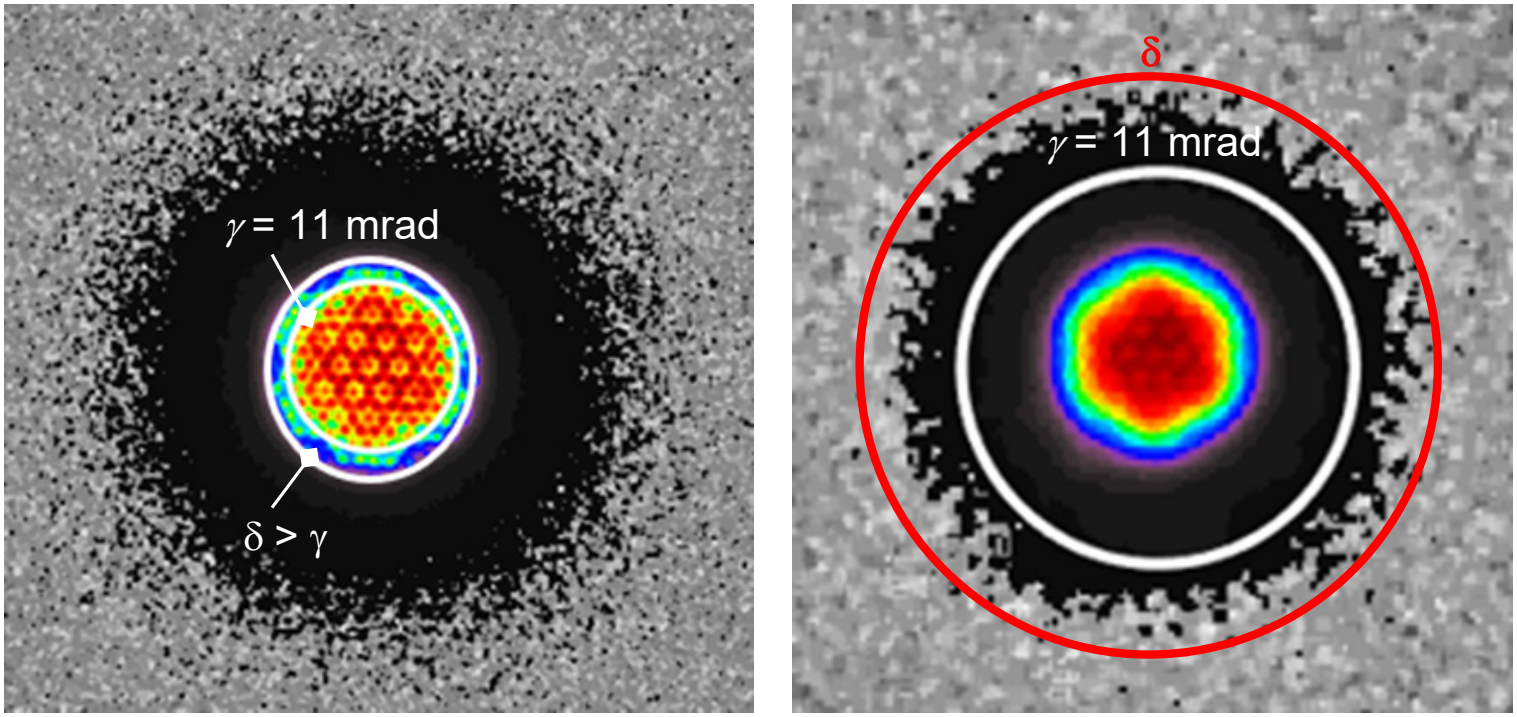
Left figure: Stage luminaire no. 25; the smallest available zoom setting (best available collimated beam) was used: 8°. As *δ* > 11 mrad and the radiance outside of 11 mrad is somewhat lower, the BLH effective radiance *L*_B_ determined with the standard method is higher than *L*_B_ determined using the simplified method. Right figure: Because of the used zoom setting for the operation of stage luminaire no. 25 (28°) the front lens was not flashed and a relatively small image was obtained. The image size of about 4.5 mrad was smaller than *γ* = 11 mrad (white circle in the right figure). As the angular subtense of the lens was even larger than 11 mrad (D = 11 cm, d_0_ = 6 m → *δ* = 18.3 mrad, see red circle in the right figure) a smaller BLH effective radiance *L*_B_ was obtained with the simplified method.

### 3.3 Variation of parameters

For the twelve stage luminaires measured in the laboratory, the following parameters were varied to quantify their influence on the measurement results.

- Measurement distance
- Zoom setting
- Accommodation distance for the standard method when the artificial eye setup was used

As example, the results obtained for stage luminaire no. 27 are given in Table 5.

The results presented in Table 5 show that

- There is little difference between simBLH and stdBLH (the artificial eye setup) in case the best collimated beam was measured (zoom = 6°) – see ratio *L*_B simBLH_ /*L*_B stdBLH_ in Table 5. For this zoom setting the front lens was flashed and the source size was similar to *δ*. The setting “best collimated beam” is especially relevant regarding workplace safety as this setting can lead to a large hazard distance (determined based on the retinal thermal limit), short permitted exposure durations *t*_max_ and therefore represent the most restrictive stage luminaire setting regarding photobiological safety.
- Once a zoom setting is used which leads to a more divergent beam (e.g. 28° or 50°) simBLH is not reliable anymore and underestimates the potential photobiological hazard. The more divergent the beam of the stage luminaire (= the higher the value used for zoom) the lower the ratio between *L*_B simBLH_ / *L*_B stdBLH_. The more divergent the beam (the less collimated the beam), the higher *t*_max_ for a given measurement/exposure distance.
- The BLH effective radiances *L*_B simBLH_ and *L*_B stdBLH_ remain nearly constant regardless of the measurement distance as long as the source size is larger than 11 mrad. A relatively small source size can be obtained using a very divergent beam and/or a long measurement distance. Once the source size is smaller than *δ* and *γ, L*_B simBLH_ and *L*_B stdBLH_ decrease and *t*_max_ increases.

In total, six stage luminaires (no. 19, 24 – 27 and 30) were measured at different distances using different zoom settings. *L*_B simBLH_ and *L*_B stdBLH_ (as measured with the artificial eye setup) measured for different zoom settings of the stage luminaire are shown in Figure 11. The ratio *L*_B simBLH_ to *L*_B stdBLH_ is plotted for different zoom settings of the stage luminaire in Figure 12.

**Figure 11.**
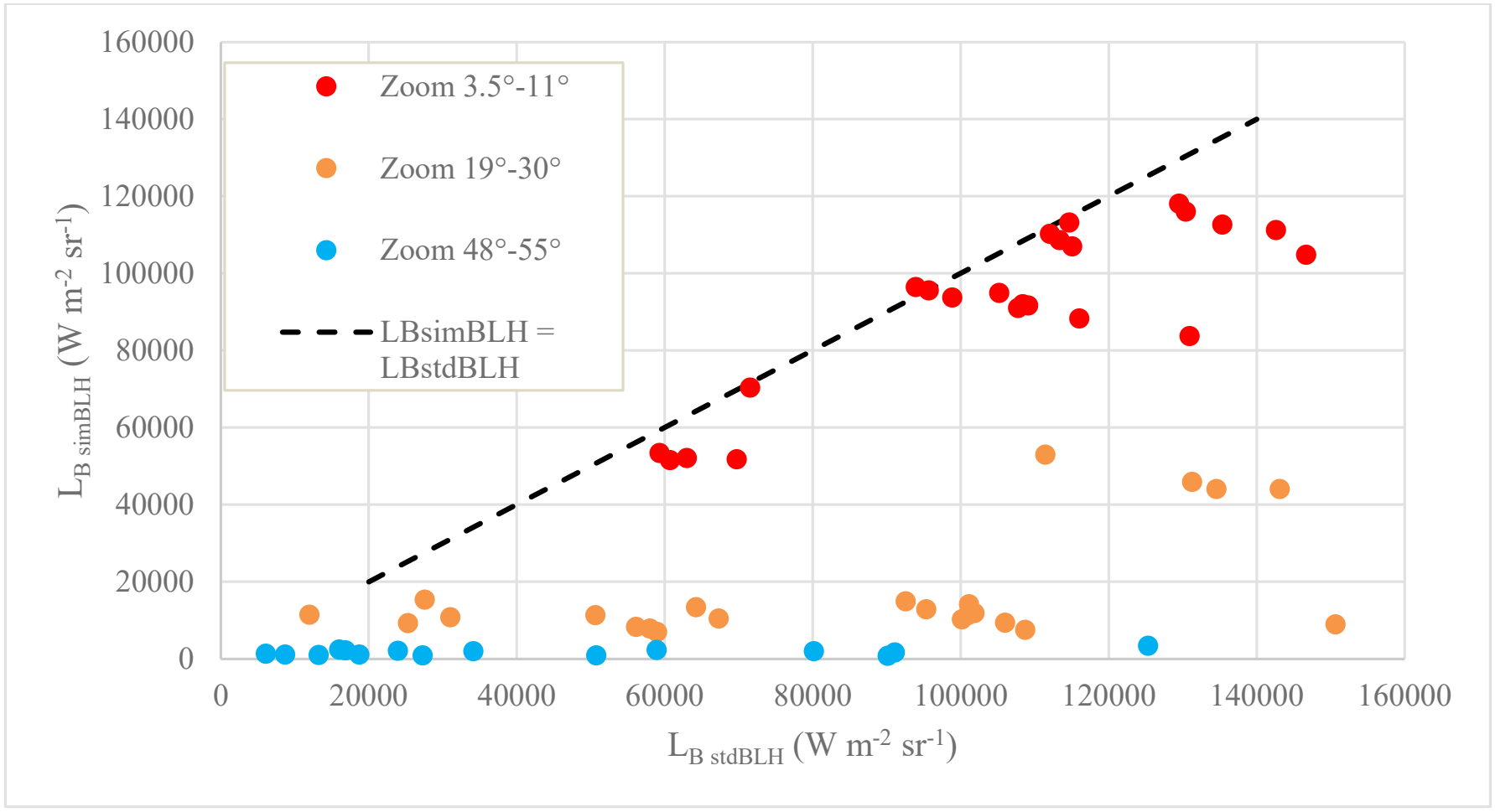
Influence of the zoom setting on *L*_B simBLH_ and *L*_B stdBLH_. For narrow zoom settings (red points, zoom setting ≤ 11°) the results are close to the black dashed line. In case identical results were measured with the simplified and standard method, the points would be directly on the black dashed line.

**Figure 12.**
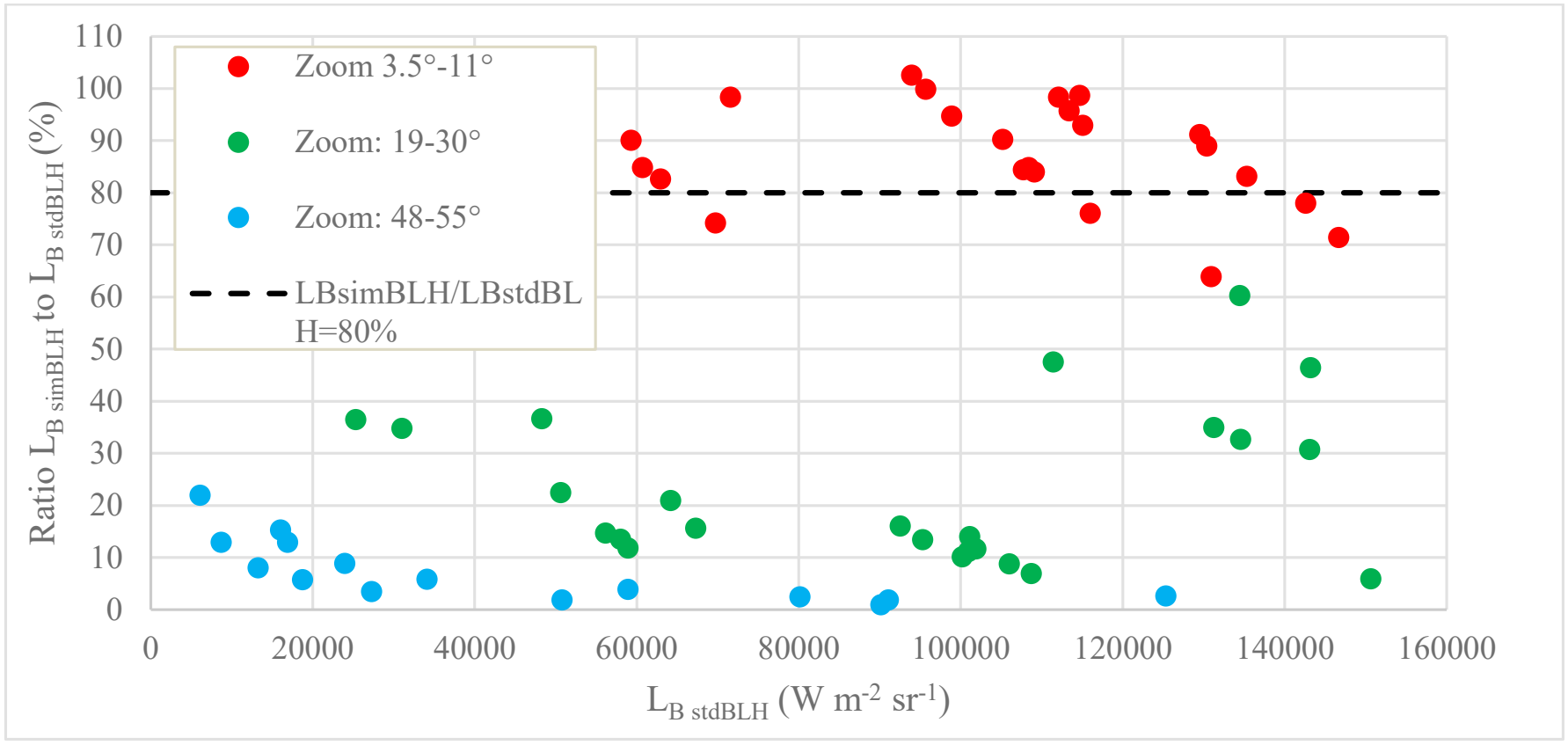
Influence of the zoom setting on ratio *L*_B simBLH_ to *L*_B stdBLH_. For most measurements using zoom settings ≤ 11° (red points) the ratio *L*_B simBLH_ to *L*_B stdBLH_ > 80 % (black dashed line).

The different zoom settings are considered in Figure 11 and Figure 12 using different colors. The results and ratios obtained for narrow zoom settings (3.5° - 11°) are plotted in Figure 11 and Figure 12 with red points (less divergent, relatively collimated beam), the results and ratios obtained for large zoom settings (48° - 55°) are plotted with blue points (very divergent beam).

In case of identical results obtained with the two different methods stdBLH and simBLH the results are on the dashed black line in Figure 11. Figure 11 shows that the results obtained for narrow zoom settings (red points, zoom ≤ 11°) are close to the dashed black line. For medium (green points) and wide zoom settings (blue points) simBLH underestimates the BLH and the results are clearly below the dashed black line.

Figure 12 shows that the smaller the zoom setting (the better collimated the beam), the better (higher percentage) the ratio between *L*_B simBLH_ and *L*_B stdBLH_. For most measurements using a zoom setting ≤ 11° (red points in Figure 12) the ratio *L*_B simBLH_ to *L*_B stdBLH_ > 80 % (black dashed line in Figure 12). In this case, e.g. for narrow zoom settings, the simplified method is a good, less complex approach to estimate the BLH of a stage luminaire. For large zoom settings the simplified method is not reliable and underestimates the BLH. For nearly all measurements using a zoom setting ≥ 48° (blue points in Figure 12) the ratio *L*_B simBLH_ to *L*_B stdBLH_ < 20 %.

A similar plot – see Figure 13 - is obtained in case the ratio between source size (determined at the 50% radiance points) to angular subtense of the lens *δ* is considered for the same six stage luminaires. In case the front lens of the stage luminaire was flashed or nearly flashed (ratio source size to d ≥ 81 % - see brown points in Figure 13), which usually can be observed in case of a less divergent beam (= small zoom setting), the ratio *L*_B simpBLH_ to *L*_B stdBLH_ > 70 %. In this case the simplified method is a good, less complex approach to estimate the BLH of a stage luminaire.

**Figure 13.**
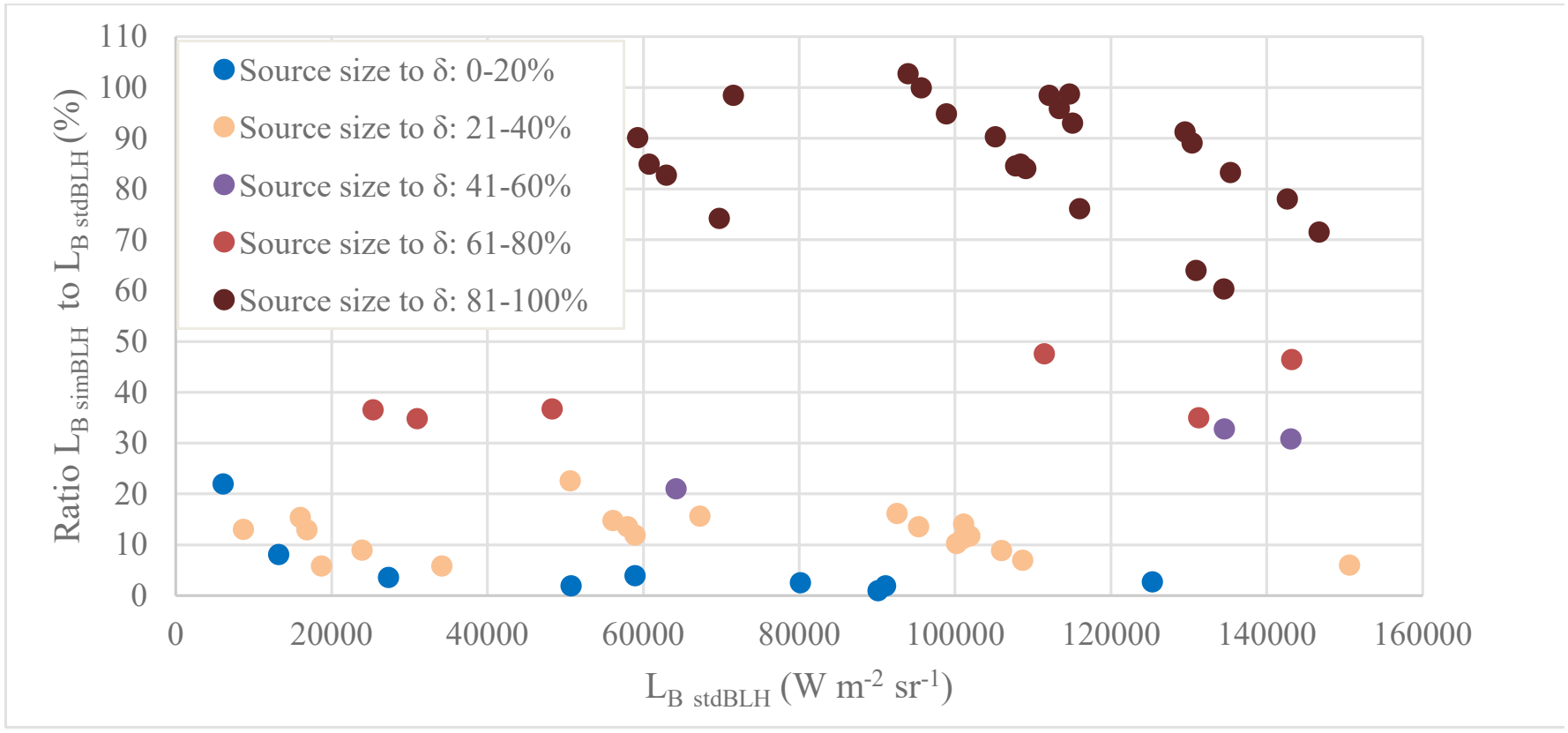
Influence of the ratio source size to *δ* on ratio L_B simBLH_ to L_B stdBLH_. For most ratios of source size to *δ* ≥ 81 % (brown points in Figure 13) the ratio L_B simBLH_ to L_B stdBLH_ > 70 %

The smaller the ratio between source size to *δ* (see blue and green points in Figure 13) the lower the ration between *L*_B simBLH_ to *L*_B AE_. In this case the BLH is underestimated by the simplified method.

The measurement distance of 6 m can be considered as short, but relatively realistic exposure distance, for actors in a theatre when illuminated by the respective stage luminaire. For this distance the angular subtense of the source was always smaller than the angular subtense of the lens *δ*, for the smallest possible zoom settings for the six stage luminaires no. 19, 24 – 27 and 30. For the six stage luminaires, the setting with the smallest zoom value has led to the highest BLH effective radiance *L*_B_ for both methods, the simplified method and the standard method using the artificial eye setup. Consequently, the simplified method can be considered as reliable for characterization of the photobiological “worst-case” at realistic exposure distances in a theatre, or generally on stages.

For the stage luminaires measured in the laboratory, different accommodation distances were considered for the measurements using the artificial eye setup. In Table 6 the results for the BLH effective radiance *L*_B_ averaged over a FOV of *γ* = 11 mrad are presented for three different accommodation distances for stage luminaire no. 27 (Robe Esprite, zoom = 5,5°, narrowest zoom setting, relatively collimated beam) when measured at a distance of 6 m (as the distance of vertex of front lens to the 7 mm aperture stop of the imaging lens of artificial eye setup). For the measurement distance of 6 m, accommodation distances between 0.8 m and ∞ (chip of the CCD-camera in the focal plane of the imaging lens) were considered. The results presented in Table 6 show that the BLH effective radiance *L*_B_ is relatively constant regardless of the considered accommodation distance. The image of the apparent source looks similar for accommodation to ∞ (see left image in Table 6) and accommodation to the lens (see central image in Table 6).

**Table 6.**
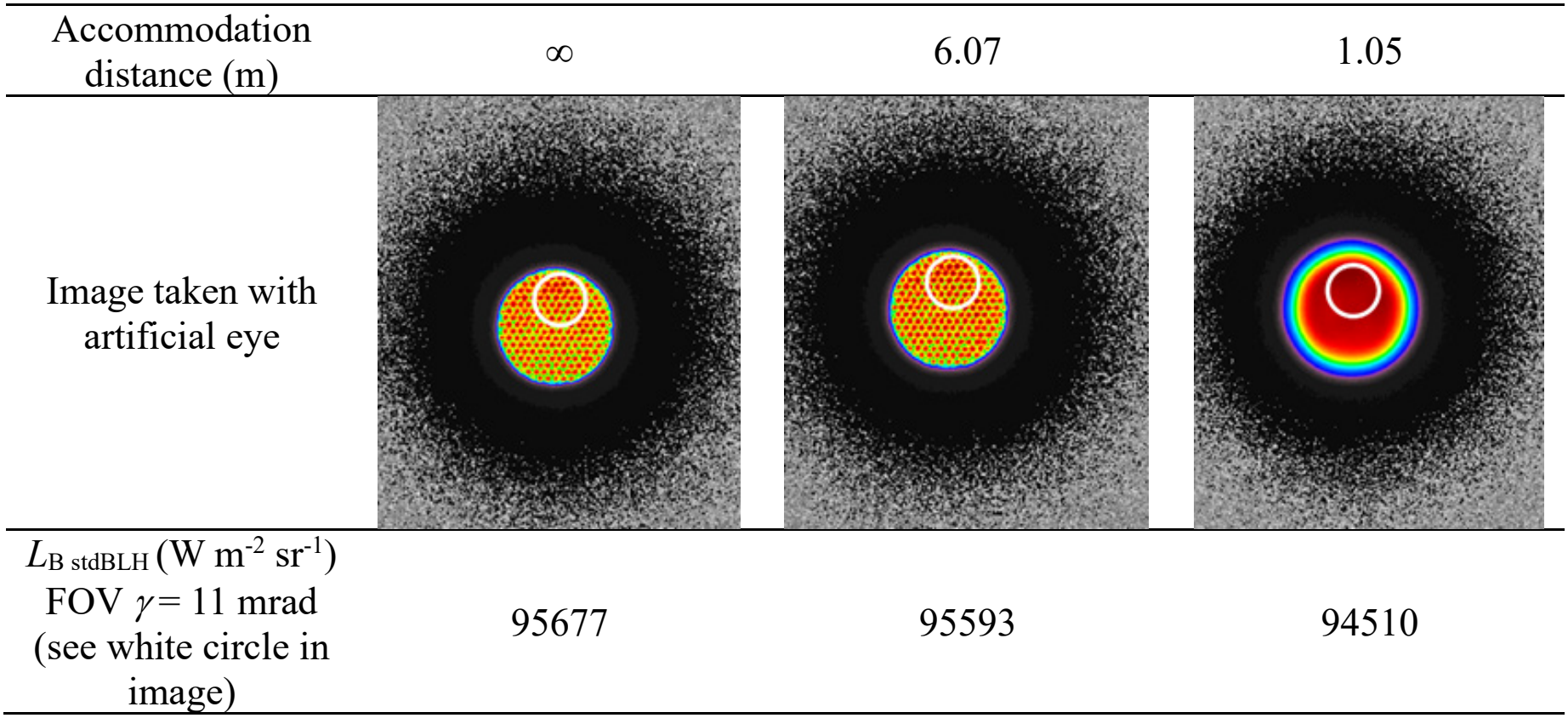
Dependence of *L*_B_ (averaged over 11 mrad) on accommodation distance when stage luminaire no. 27 (Robe Esprite) was measured at 6 m.

| Accommodation distance (m) | ∞ | 6.07 | 1.05 |
|---|---|---|---|
| Image taken with artificial eye |  |  |  |
| *L*<sub>B stdBLH</sub> (W m<sup>-2</sup> sr<sup>-1</sup>)<br>FOV *γ* = 11 mrad<br>(see white circle in image) | 95677 | 95593 | 94510 |

For accommodation distances far in front of the stage luminaire a blurred image was obtained (see right image in Table 6) but *L*_B_ decreased only marginally. For the stage luminaires measured in the laboratory, the highest BLH effective radiances *L*_B_ were measured for accommodation distances between the lens of the spotlight and ∞.

## 4. Discussion

### 4.1 Photobiological hazards

Modern LED- or laser-based stage luminaires emit solely visible light and therefore require assessment of the retinal hazards “blue light” and “retinal thermal”. The AORD [9] establishes minimum workplace protection requirements. Its limits and national transpositions remain legally binding in the EU, although ICNIRP 2013 [4] revised some limits and the retinal thermal weighting function *R*(λ). For BLH, AORD assessment is identical to ICNIRP 2013 when the radiance limit also applies to sources below 11 mrad and CIE S009 averaging angles are used, interpreting 110 mrad as applicable at 10 000 s.

Outside of the European Union, if the national legislation permits this flexibility, the exposure limits, action spectra and methods (e.g. regarding the applicable averaging FOV for radiance measurements) given by ICNIRP represent the state of the art and should therefore be used for the evaluation of workplaces.

In case a workplace with stage luminaires was evaluated using the limits and methods according to the AORD more restrictive results would have been obtained especially for the hazard “retinal thermal” as the action spectrum *R*(λ) is much higher in the blue region of the visible light, compared to the ICNIRP 2013 Guidelines. Modern stage luminaires based on LED or laser technology usually have a peak in the blue region of the visible light as they either use blue LEDs (converted by a phosphor layer or in combination with green and red LEDs) or blue lasers (converted by a phosphor layer or in combination with green and red lasers) as electrical light source. The measurements conducted on the 30 stage luminaires were also analyzed regarding the hazard “retinal thermal”. Not any of the 30 stage luminaires has exceeded the limit according to the 2013 ICNIRP Guidelines for hazard “retinal thermal” conducted at measurement distance d_0_ listed in Table 2 and the stage luminaire setting given in Table 3. In case the requirements of the AORD were applied for the measurement and analysis, stage luminaires no. 26 and 27 exceed the retinal thermal limit for the exposure duration of 10 s. Stage luminaire no. 30 even exceeds the retinal thermal limit for the exposure duration of 0,25 s.

The results obtained for the hazard “retinal thermal” show that when the assessment is performed based on ICNIRP 2013 Guidelines, it should be sufficient to focus on the retinal photochemical hazard (BLH) whenever a stage luminaire is evaluated reading photobiological safety at the workplace. The usual exposure distances at stages are relatively large and for these large distances the limit for hazard “retinal thermal” was not exceeded for the measured stage luminaries in case the limit and requirements according to ICNIRP 2013 Guidelines are applied. However, should the hazard “retinal thermal” be assessed at the workplace, the same alternative simplified approach can be applied for this photobiological hazard as presented in 2.5.3 for the BLH. Instead of the spectral weighting with *B*(λ), the weighting function *R*(λ) is used to obtain the retinal thermal effective irradiance *E*_R_:

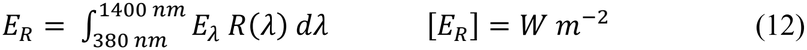

*L*_R_ is calculated in the same way as *L*_B_ is calculated in the examples presented in 2.5.3. *L*_R_ must be compared to the limit

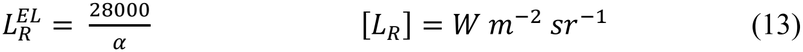

*a* is defined as the angle subtended by the lens, since this is worst case maximum:

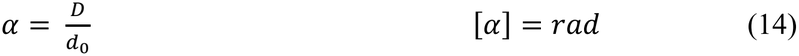

Some of the measured stage luminaires which use halogen lamps or HMI lamps as light source also emit ultraviolet (UV) and infrared (IR) radiation. ICNIRP Guidelines ([4] for IR and [25] for the UV) and the AORD [9] specify exposure limits for photobiological hazards in the UV and IR to protect the skin and anterior eye media. None of the measured stage luminaires with halogen or HMI lamps as light source have exceeded any UV or IR limit according to ICNIRP or the AORD when measured at the distances d_0_ listed in Table 2 and the stage luminaire setting given in Table 3. If a limit for a photobiological hazard in the UV or IR would have been exceeded, this radiation can be eliminated relatively easily by technical measures like the use of specific filters.

### 4.2 Potential photobiological hazard and type of light source

The presented data show that the BLH is the most important photobiological hazard to evaluate in case a workplace with stage luminaires is assessed regarding photobiological safety. The results gathered in this study and an older study [25] allows a ranking of stage luminaires regarding their potential photobiological hazard according to the type of light source (see Figure 14). In case of halogen lamps as light source it is very unlikely that a workplace exposure limit is exceeded. If LEDs, HMI lamps or lasers are used as light sources in stage luminaires, it is more likely that a workplace exposure limit is exceeded.

**Figure 14.**
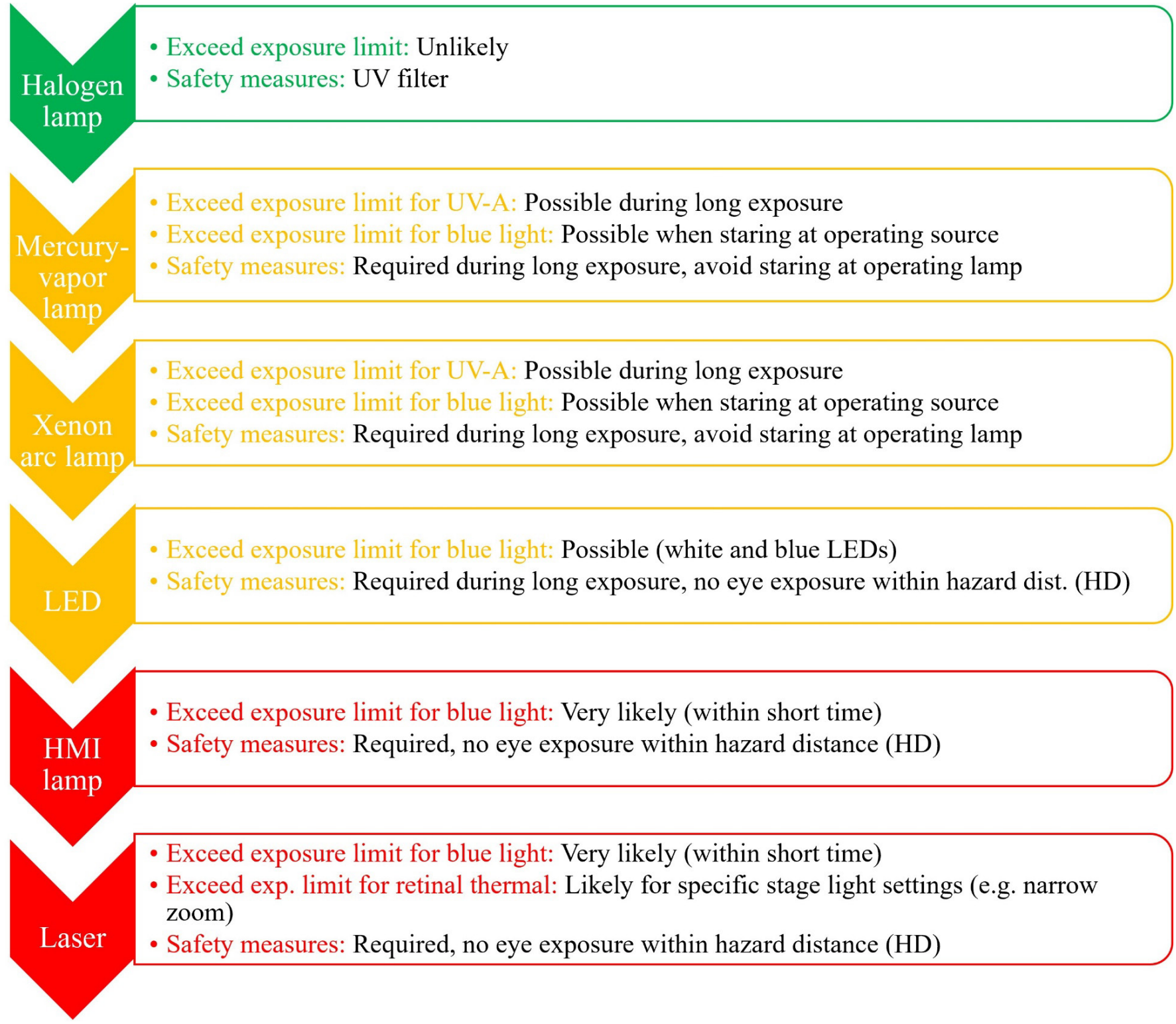
Ranking of electrical light sources used in stage luminaires based on their potential photobiological hazard and their probability to exceed an exposure limit according to [4] or [9]. Top: Electrical light sources with low potential photobiological hazard and low probability to exceed a limit; Bottom: Electrical light sources with high potential photobiological hazard and high probability to exceed a limit.

### 4.3 Maximum exposure duration t_max_

The maximum exposure durations *t*_max_ given in Table 4 seem relatively short. For 12 of the 30 stage luminaires the time to reach the BLH radiance dose limit of 1 MJ m^-2^ sr^-1^ is shorter than 20 s (*t*_max_ < 20 s). The BLH is a photochemical effect and consequently all exposures over an 8 h workday must be considered and the accumulated dose within an 8 h workday must be compared with the limit.

All luminaires were assessed under worst-case settings: narrowest zoom, highest CCT, maximum emission without dimming, and no filters or gobos. Other settings would yield longer *t*_max_. The following parameters affect the maximum exposure duration *t*_max_ and have to be considered when stage luminaires are evaluated:

- Stage luminaire settings The worst-case (shortest *t*_max_) should be obtained for the best collimated beam (narrowest zoom setting), maximum power, highest CCT and no use of any filters or gobos. In Table 20 of [25] it is shown that *t*_max_ for an HMI-profile stage luminaire can be prolonged from 29 s in case the narrowest zoom is used, to more than 10000 s in case the widest zoom setting is used (measurement distance 14.9 m). The example presented in Table 7 show that *t*_max_ can be prolonged considerably in case a wider zoom setting is used.
- Gaze behavior of exposed person The viewing direction/gaze behavior significantly influences whether safety limit values for BLH exposure are exceeded or not. Larger eye movements reduce effective retinal irradiance. The small averaging angles defined by ICNIRP [4] and IEC 62471 represent conservative worst-case assumptions, so direct-viewing assessments may overestimate actual stage hazards. Section 8.8 of [25] proposes less conservative assessment using wider eye movements and averaging FOV. ICNIRP 2013 [4] and the Austrian occupational safety guide [20] also allow larger averaging angles when justified by a safety analysis of realistic eye movements.

**Table 7.** t_max_ for stage luminaire no. 27 for a measurement distance of 10 m for the narrowest zoom setting (6°) and a medium zoom setting (28°) based on the BLH effective radiance *L*_B AE_ obtained with the artificial eye setup (averaging FOV *γ* = 11 mrad).

| Zoom setting | *L*<sub>B AE</sub><br>(W m<sup>-2</sup> sr<sup>-1</sup>) | *t*<sub>max</sub><br>(s) |
|---|---|---|
| 6° | 9.40E+04 | 10.6 |
| 28° | 2.76E+04 | 36.3 |

Luminaire settings and gaze behavior strongly affect *t*_max_; section 8 of [25] details additional parameters.

This project quantified hazard under worst-case settings and direct viewing. Workplace assessments should consider frequently used, realistic settings; worst-case settings never used in practice need not be included.

### 4.4 Limitations of simBLH

simBLH matches well with stdBLH for narrow zoom settings and nearly homogeneous source images. The front lens is usually fully flashed and beam divergence low, typically representing the worst case with short *t*_max_. simBLH can therefore characterize this condition well.

For wider zoom settings or inhomogeneous source images, simBLH underestimates the hazard, yielding lower *L*_B_ and longer *t*_max_ than stdBLH. Workplace assessors must account for this limitation.

## 5. Conclusion

The BLH was identified as the most relevant photobiological hazard for modern stage luminaires under realistic stage exposure conditions. The hazards for UV, IR and retinal thermal were not critical at the evaluated distances under the applied ICNIRP guidelines, but 18 of 30 luminaires exceeded the prolonged-exposure BLH limit and required additional radiance assessment. LED-, HMI- and laser-based luminaires had the highest hazard potential, particularly under narrow-beam, high-output settings.

simBLH yielded results close to stdBLH for collimated beams, a fully flashed front lens limiting the source image, and homogeneous source images. Under these conditions, deviations were below 20 %, supporting practical worst-case BLH estimation at realistic stage distances. The alternative simplified method offers event-industry users a relatively simple but appropriate evaluation procedure.

Nevertheless, for wider zoom settings or inhomogeneous source images, the alternative simplified method underestimates the hazard. Consequently, the more complex standard method must be applied.

Worst-case exposure durations can be very short for modern high-power luminaires. These estimates are conservative because gaze behavior and operating conditions influence actual exposure. Employee information and training may therefore be necessary. Workplace assessments should combine robust measurements with realistic use scenarios.

## Data Availability

All data produced in the present work are contained in the manuscript

## Acknowledgements

The authors thank PEROSH for providing the framework within which the HiPoSisAs project took place. Frequent support of the participating OSH institutes (BAuA, CIOP-PIB, IFA, INAIL, INRS, Unisanté) and cooperative partners (DGUV, GL Optic, JETI, OSRAM) allowed the experimental evaluation of the proposed simplified BLH risk assessment approach on European level. The authors especially thank the Austrian Workers’ Compensation Board (AUVA) for making it possible to Seibersdorf Labor GmbH to participate in this PEROSH project, the theatre “Next Liberty” (Graz, Austria) for the realization of the field study measurements, the opera “Volksoper” (Vienna, Austria) and the company “Signal” (Knittelfeld, Austria) for providing stage luminaires for the measurement in the laboratory.

## Declaration of generative AI use

The authors report generative AI was partially used for copyediting and language refinement (ChatGPT-6.1 Sol) but not used for any other use case in their research or preparation of this manuscript.

## Ethics approval and consent to participate

Ethics committee approval and informed consent were not required because this study did not involve human participants, human biological material, or human participant data. The investigation was limited to physical measurements of optical radiation emitted by stage luminaires and the quantitative assessment of the associated potential photobiological hazards. No individuals were recruited, examined, observed, or exposed as research participants, and no physiological responses or health outcomes were investigated. The assessment concerned potential hazards inferred from the measured optical emissions, rather than effects experimentally observed in humans. Consequently, ethics approval and consent to participate were not applicable. No formal exemption from an ethics committee was sought or obtained.

## References

[1] O’Hagan J, Khazova M, Price L. Low-energy light bulbs, computers, tablets and the blue light hazard. Eye 2016, 30, 230–233. 10.1038/eye.2015.261

[2] Hietanen MTK, Hoikkala MJ. Ultraviolet radiation and blue light from photofloods in television studios and theaters. Health Phys 1990, 59, 193–198.

[3] Salsi, S.; Barlier-Salsi, A. Exposure to scenic lighting devices: risk to the health of entertainment professionals. Radioprotection 2013, 48, 391–410. In French only, 10.1051/radiopro/2013064.

[4] International Commission on Non-Ionizing Radiation Protection. ICNIRP guidelines on limits of exposure to incoherent visible and infrared radiation. Health Phys. 2013;105(1):74–96. doi:10.1097/HP.0b013e318289a611

[5] Photobiological safety of lamps and lamp systems, Geneva, International Electrotechnical Commission (IEC); 2006, IEC 62471:2006

[6] Schulmeister K, Buberl A, Weber M, Kitz E. Simplified method to assess the UV and blue light hazard of lamps. Proceeding of the International Laser Safety Conference, March 18-21 2013, Orlando, Florida, 357–365, Published by the Laser Institute of America, 2013, Orlando, Florida, USA

[7] American Conference of Governmental Industrial Hygienists. 2009 TLVs and BEIs: Threshold limit values for chemical substances and physical agents and biological exposure indices; ACGIH: Cincinnati, USA, 2009

[8] Bauer, S. Blue-light hazard risk assessment of incoherent high-power spotlights. The Planck Approximation, baua: Report, 1st ed.; Federal Institute for Occupational Safety and Health: Dortmund, Germany, 2022. 10.21934/baua:bericht20220825.

[9] The European Parliament and the Council of the European Union. Directive 2006/25/EC of the European Parliament and of the Council of 5 April 2006 on the Minimum Health and Safety Requirements Regarding the Exposure of Workers to Risks Arising from Physical Agents (Artificial Optical Radiation) (19th Individual Directive within the Meaning of Article 16(1) of Directive 89/391/EEC)

[10] International Commission on Non-Ionizing Radiation Protection. ICNIRP guidelines on limits of exposure to broad-band incoherent optical radiation (0.38 to 3 μm). Health Phys. 1997;73 (3):539–554

[11] Photobiological safety of lamps and lamp systems – Part 5: Image projectors, Geneva, International Electrotechnical Commission (IEC); 2015, IEC 62471-5:2015

[12] Photobiological safety of lamps and lamp systems – Part 7: Light sources and luminaires primarily emitting visible radiation, Geneva, International Electrotechnical Commission (IEC); 2013, IEC 62471-7:2023

[13] CIE lighting vocabulary, https://cie.co.at/eilvterm/17-21-049

[14] Schulmeister K, Concepts in dosimetry related to laser safety and optical radiation hazard evaluation, SPIE Vol. 4246, Proceedings of Laser and Noncoherent Light Ocular Effects: Epidemiology, Prevention, and Treatment III, pp 104–116, San Jose 2001, Ed. B. E. Stuck and M. B. Belkin. https://www.seibersdorf-laboratories.at/fileadmin/user_upload/docs/le/las/publ/2001_spie_concepts_in_dosimetry_related_to_laser_safety_and_optical_radiation_hazard_evaluation_schulmeister.pdf

[15] National Bureau of Standards NBS Technical note series 910 “Self-study manual on optical radiation measurements” Part I – Concepts; Chapters 1 to 3 (radiance, spectral distribution) https://nvlpubs.nist.gov/nistpubs/Legacy/TN/nbstechnicalnote910-1.pdf

[16] Dr. Steven Jacques lecture notes on radiometry: https://omlc.org/classroom/ece532/class1/

[17] Photobiological safety of lamps and lamp systems, Vienna, International Commission on Illumination (CIE); 2002, CIE S009/E:2002

[18] International Commission on Non-Ionizing Radiation Protection. ICNIRP guidelines. Revision of guidelines on limits of exposure to laser radiation of wavelengths between 400 nm and 1.4 μm. Health Phys. 2000;79 (4):431–440

[19] European Commission, Non-binding guide to good practice for implementing Directive 2006/25/EC ‘Artificial Optical Radiation’, 2010, doi: 10.2767/74218 https://op.europa.eu/en/publication-detail/-/publication/556b55ab-5d1a-4119-8c5a-5be4fd845b68/language-en

[20] Zentral-Arbeitsinspektorat. Künstliche optische Strahlung - Evaluierung von biologischen Gefahren durch Lampen und Laser – Leitfaden, Österreichische Arbeitsschutzstrategie 2007-2012, Bundesministerium für Arbeit, Soziales und Konsumentschutz, Wien, Österreich 2013. In German only https://www.arbeitsinspektion.gv.at/Zentrale_Dokumente/Gesundheit_im_Betrieb/evaluierung_von_biologischen_gefahren_durch_lampen_und_laser.pdf

[21] Bauer S, Berget M, Borra M, Brissinger D, Brose M, Görlich S, Halbritter W, Heepenstrick T, Janßen M, Kitz E, Kubica J M, Lowcewicz M, Marro M, Militello A, Pelko M, Rybczynski A, Weber M. Wolska A. Proposal and practicality of an alternative blue-light hazard risk assessment method for high-intensity white-light sources at workplaces. International Journal of Occupational Safety and Ergonomics (JOSE). 2024, 1–10. doi: 10.1080/10803548.2024.2317050

[22] Schulmeister K. The dependence of the apparent source on exposure position. Ophthalmic Technologies XV, Fabrice Manns, Per G. Söderberg, Arthur Ho, Bruce E. Stuck, Micheal Belkin, Editors, Proc. SPIE Vol. 5688, 2005, doi: 10.1117/12.608423

[23] Schulmeister K. Extended source AEL Analysis of Scanned Laser Emission for IEC 60825-1. Edition 2, 2025, White Paper, Seibersdorf Labor GmbH. https://www.seibersdorf-laboratories.at/fileadmin/user_upload/docs/le/las/publ/whitepaper_scanned-laser-emission.pdf

[24] International Commission on Non-Ionizing Radiation Protection. ICNIRP guidelines on limits of exposure to ultraviolet radiation of wavelengths between 180 nm and 400 nm (incoherent optical radiation). Health Phys. 2004;87(2):171–186. https://www.icnirp.org/cms/upload/publications/ICNIRPUV2004.pdf

[25] Weber, M.; Schulmeister, K.; Kitz, E. Report Nr. 53: Optische Strahlung - UV und Blaulichtgefährdung von Theater- und Bühnenbeleuchtung; AUVA und Seibersdorf Labor GmbH: Vienna, Austria, 2016. In German only

